# Distinct glomerular complement changes accompany proteinuria and reduced kidney function in IgA nephropathy

**DOI:** 10.64898/2026.11.29.26369222

**Authors:** Shaun G. Hong, Gyuri Park, Jae-ik Oh, Jung Hun Koh, Hong-Beom Park, Hyunah Ku, Myeongseop Kim, Youmin Shin, Jeong Ho Joo, Hyun Je Kim, Young-Gon Kim, Jeong Seok Lee, Ara Ko, Jinsun Lee, Hajeong Lee, Seung Seok Han, Yaerim Kim, Jinkyung Kwon, Jeonghwan Lee, Jung Pyo Lee, Ji In Park, Jung Tak Park, Jung Nam An, Kyung-Chul Moon, Dohyun Han, Sehoon Park, Dong Ki Kim, the KORNERSTONE investigators

**Affiliations:** Division of Nephrology, Department of Internal Medicine, Seoul National University Hospital, Seoul, Republic of Korea; Weldon School of Biomedical Engineering, Purdue University, West Lafayette, IN, USA; Molecular Medicine and Biopharmaceutical Sciences, WCU Graduate School of Convergence Science and Technology, Seoul National University, Seoul, Republic of Korea; Department of Translational Medicine, Seoul National University College of Medicine, Seoul, Republic of Korea; Department of Biomedical Sciences, Seoul National University College of Medicine, Seoul, Republic of Korea; Department of Biomedical Sciences, Seoul National University Graduate School, Seoul, Republic of Korea; Department of Transdisciplinary Medicine, Seoul National University Hospital, Seoul, Republic of Korea; Seoul AI School, a Seoul School of Integrated Sciences and Technologies University, Seoul, Republic of Korea; Graduate School of Medical Science and Engineering, Korea Advanced Institute of Science and Technology (KAIST), Daejeon, Republic of Korea; Department of Microbiology and Immunology, Seoul National University College of Medicine, Seoul, Republic of Korea; Interdisciplinary Program in Artificial Intelligence (IPAI), Seoul National University, Seoul, Republic of Korea; Department of Medicine, Seoul National University College of Medicine, Seoul, Republic of Korea; Healthcare AI Research Institute, Seoul National University Hospital, Seoul, Republic of Korea; Division of Nephrology, Department of Internal Medicine, Seoul National University College of Medicine, Seoul, Republic of Korea; Division of Nephrology, Department of Internal Medicine, Keimyung University School of Medicine, Daegu, Republic of Korea; Division of Nephrology, Department of Internal Medicine, Seoul National University Boramae Medical Center, Seoul National University College of Medicine, Seoul, Republic of Korea; Division of Nephrology, Department of Internal Medicine, Kangwon National University Hospital, Kangwon National University School of Medicine, Chuncheon, Republic of Korea; Division of Nephrology, Department of Internal Medicine, Severance Hospital, Yonsei University College of Medicine, Seoul, Republic of Korea; Division of Nephrology, Department of Internal Medicine and Kidney Research Institute, Hallym University Sacred Heart Hospital, Anyang, Republic of Korea; Department of Pathology, Seoul National University Hospital, Seoul, Republic of Korea; Department of Pathology, Seoul National University College of Medicine, Seoul, Republic of Korea; Kidney Research Institute, Seoul National University, Seoul, Republic of Korea

**Keywords:** IgA nephropathy, complement, complement receptor 1, podocyte, proteinuria, glomerular proteomics, spatial transcriptomics

## Abstract

**Background:** Complement inhibition reduces proteinuria in IgA nephropathy (IgAN), yet which glomerular complement components accompany proteinuria, and which accompany loss of kidney function, is not known.

**Methods:** We measured the glomerular proteome by liquid chromatography–tandem mass spectrometry of laser-microdissected glomeruli from 237 patients with IgAN and 51 living kidney donors, and related 2,066 proteins to proteinuria and estimated glomerular filtration rate (eGFR), each adjusted for the other. Single-nucleus RNA sequencing and single-cell-level spatial transcriptomics identified the expressing cells, and 214 patients were followed after biopsy.

**Results:** IgAN glomeruli contained more C3, factor H-related proteins and terminal components than donor glomeruli and less complement receptor 1 (CR1). Heavier proteinuria was accompanied by lower CR1 and by more C4, C4b-binding protein and C1q, which correlated more closely with IgM than with IgA. Lower eGFR was instead accompanied by more C3, C9 and factor H-related proteins deposited with polymeric IgA1, with more complement relative to IgA and more cleaved C3. Podocyte CR1 RNA paralleled the protein. Over a median of 9.1 years, more glomerular C9 was associated with faster loss of eGFR (−0.46 mL/min/1.73 m^2^ per year per standard deviation), whereas higher CR1 was associated with complete remission of proteinuria (hazard ratio, 1.42).

**Conclusions:** Proteinuria in IgAN accompanies loss of podocyte CR1, and reduced kidney function accompanies IgA-associated deposition of C3, factor H-related proteins and terminal components. The two patterns relate to the subsequent course in different ways.

## 1 Introduction

IgA nephropathy (IgAN) is the most common primary glomerulonephritis worldwide [1]. Two clinical measures guide its management. Proteinuria reflects injury to the glomerular filtration barrier, and its reduction is accepted as a surrogate end point in clinical trials [2]. The estimated glomerular filtration rate (eGFR) reflects the remaining filtration capacity, and its slope predicts kidney failure [3]. Treatment decisions draw on both [4], yet the two often diverge in the same patient, suggesting partly different processes in the glomerulus.

Complement has become a therapeutic target in IgAN. Inhibition of factor B with iptacopan reduced proteinuria [5] and slowed the decline in eGFR [6], and inhibitors of C5 [7], MASP-2 [8], C5 synthesis [9], factor B synthesis [10] and the C5a receptor [11] have been tested. These agents act at different steps of the cascade, whereas the biopsy report gives a single immunofluorescence grade for C3, and which steps are active in a given patient remains unknown.

Individual steps have distinct clinical correlates. The membrane attack complex co-localizes with mesangial IgA [12], and glomerular deposition of lectin-pathway components [13] and of mesangial C4d [14] is associated with more severe disease. Glomerular factor H-related protein 5 is increased in progressive disease [15], and deletion of the genes encoding factor H-related proteins 1 and 3 is associated with protection from IgAN [16]. CR1, the receptor for C3b and C4b on podocytes [17], is reduced in IgAN with impaired kidney function [18]. Laser-microdissection proteomics measures these components together [19] and, in IgAN, has linked glomerular complement to progression [20], defined molecular subtypes [21] and described the immunoglobulin and complement composition of the deposits [22], but the components that accompany proteinuria have not been separated from those that accompany reduced filtration.

In this study, we asked which complement components in IgAN glomeruli are associated with proteinuria and which with reduced eGFR, whether these associations hold across the clinical categories used in practice, which kidney cells express the components that differ, and whether they are associated with the course after biopsy.

## 2 Methods

### 2.1 Participants

Glomerular proteomic and single-cell-level spatial transcriptomic data were generated from archival formalin-fixed, paraffin-embedded kidney biopsy tissue of Seoul National University Hospital, and single-nucleus RNA sequencing data came from KORNERSTONE, a prospective multicenter kidney biopsy cohort and biobank in Korea [23]. All 237 IgAN biopsies in the first laser-microdissection proteomic series were analyzed, together with 51 control samples, one from each of 51 living kidney donors biopsied at implantation; samples of 11 other diagnoses in the same series were used for comparison (Supplementary Table S1). eGFR was calculated with the 2021 CKD-EPI creatinine equation [24], and the urine protein-to-creatinine ratio (UPCR), the Oxford MEST-C scores [25], the mesangial C3 immunofluorescence grade and the proportion of globally sclerosed glomeruli were recorded at biopsy. No patient had received immunosuppressive treatment or a complement inhibitor before biopsy.

### 2.2 Glomerular proteomics by liquid chromatography–tandem mass spectrometry

Ten non-sclerosed glomeruli per biopsy were laser-microdissected from 10-µm formalin-fixed, paraffin-embedded sections and pooled into one sample, digested in a single well with a one-pot protocol [26], and analyzed by liquid chromatography–tandem mass spectrometry with data-independent acquisition on an Orbitrap Exploris 480 (Thermo Fisher Scientific) in eight batches, each containing IgAN and control samples. Spectra were searched with directDIA+ in Spectronaut 21.0 [27] against the UniProtKB/Swiss-Prot human proteome at 1% precursor and protein false discovery rates; protein-group abundances were log_2_-transformed and median-normalized within each sample without imputation, leaving 4,230 human protein groups. The IgA1 heavy-chain group (P01876) is referred to as IgA. Immunoglobulin subclasses were quantified from subclass-specific peptides in a second search, and peptides of C3 and C4 were assigned to the fragments formed during activation (Supplementary Methods).

### 2.3 Statistical analysis

Each protein was related to UPCR adjusted for eGFR, and to eGFR adjusted for log(1 + UPCR), by partial Spearman correlation with age, sex, acquisition batch and the proportion of globally sclerosed glomeruli as covariates (primary model). The screen comprised the 2,066 protein groups detected in at least half of the biopsies, with the false discovery rate (q) controlled across the 4,132 tests [28]. The primary model was further adjusted for the Oxford MEST-C scores and mesangial C3 grade, for large plasma proteins (fibrinogen chains and *α*_2_-macroglobulin) and for nine podocyte proteins. Co-expression modules were defined without clinical information by hierarchical clustering, and each module score was the mean standardized abundance of its members (Supplementary Methods). Differences from controls and between clinical categories were estimated by linear regression adjusted for age, sex and batch; correlations between proteins were adjusted for the same covariates.

### 2.4 Follow-up and kidney outcomes

Serial eGFR and UPCR were obtained from the laboratory records of Seoul National University Hospital. The primary outcome was a sustained 40% decline in eGFR, confirmed over at least 28 days from 3 months after biopsy [29], or kidney failure, defined as the start of dialysis or kidney transplantation in the hospital records or a sustained eGFR below 15 mL/min/1.73 m^2^, whichever came first. Secondary outcomes were the chronic eGFR slope and complete remission of proteinuria (UPCR below 0.3 g/g) [30]. Cox and mixed models were adjusted for age, sex, eGFR and UPCR at biopsy, and further for the Oxford MEST-C scores, mean arterial pressure and renin–angiotensin blockade [31]. The two module scores, CR1 and the ratio of C3 to IgA were specified before the follow-up data were analyzed.

### 2.5 Single-nucleus RNA sequencing

Single-nucleus RNA sequencing covers the whole transcriptome and was used to identify the kidney cell types that express each complement gene. Of the 125 samples with single-nucleus RNA sequencing in the KORNERSTONE cohort, 10 did not pass quality control because too few nuclei were recovered (fewer than 1,000 per sample), leaving 115 participants: 31 with IgAN, 69 with other glomerular diseases and 15 nephrectomy controls (Supplementary Table S1).

### 2.6 Single-cell-level spatial transcriptomics

Single-cell-level spatial transcriptomics with a 5,101-probe panel [32] keeps each cell in its tissue position, so that podocytes can be studied within individual glomeruli. The panel was applied to 154 participants, including 60 with IgAN and 24 living-donor controls; in 45 patients the spatial and proteomic measurements came from the same biopsy. Differences from controls were estimated from participant-level pseudobulk counts [33] with DESeq2 [34], adjusted for age, sex, batch and transcript depth, and CR1 RNA per podocyte and per glomerulus was related to UPCR with adjustment for age, sex, eGFR and transcript depth (Supplementary Methods).

### 2.7 Ethical considerations

The study was conducted in accordance with the Declaration of Helsinki and was approved by the Institutional Review Board of Seoul National University Hospital (IRB No. 2502-052-1611). Archival biopsy tissue, including the zero-time biopsies of living donors, was used based on written consent for the research use of human biospecimens obtained at biopsy, and KORNERSTONE participants gave written informed consent for the research use of their biospecimens and clinical data.

## 3 Results

### 3.1 Complement proteins in IgAN glomeruli

The 237 patients were mostly young adults with preserved kidney function (median age, 37 years; median eGFR, 99.7 mL/min/1.73 m^2^; median UPCR, 0.88 g/g), although 97 had a UPCR of at least 1 g/g and 27 an eGFR below 60 mL/min/1.73 m^2^ (Table 1). Compared with living-donor controls, IgAN glomeruli contained more of almost every component of the complement cascade (Figure 1a), with the largest differences in factor H-related protein 1 (log_2_ difference, 2.64; 95% CI, 2.34 to 2.94) and C3. The main exception was CR1, which was lower than in controls (−1.00; −1.17 to −0.82), whereas the membrane regulators CD55 and CD59 did not differ. IgA1 was present in every biopsy; IgA2-specific peptides were detected in 69 (29%), a rate that more likely reflects the lower abundance of IgA2 than its absence, as immunofluorescence detects mesangial IgA2 in nearly all IgAN biopsies [35]. J chain and IgM were also more abundant than in controls, IgG1 and IgG2 modestly so, and IgG3 not (Figure 1b; Supplementary Figure S1). Tissue C3 rose with the mesangial C3 immunofluorescence grade, but only moderately (*ρ* 0.44), and biopsies of the same grade differed widely in C3 content (Figure 1c); across patients, complement varied continuously, in parallel with IgA, rather than in a few grades (Figure 1d).

**Figure 1.**
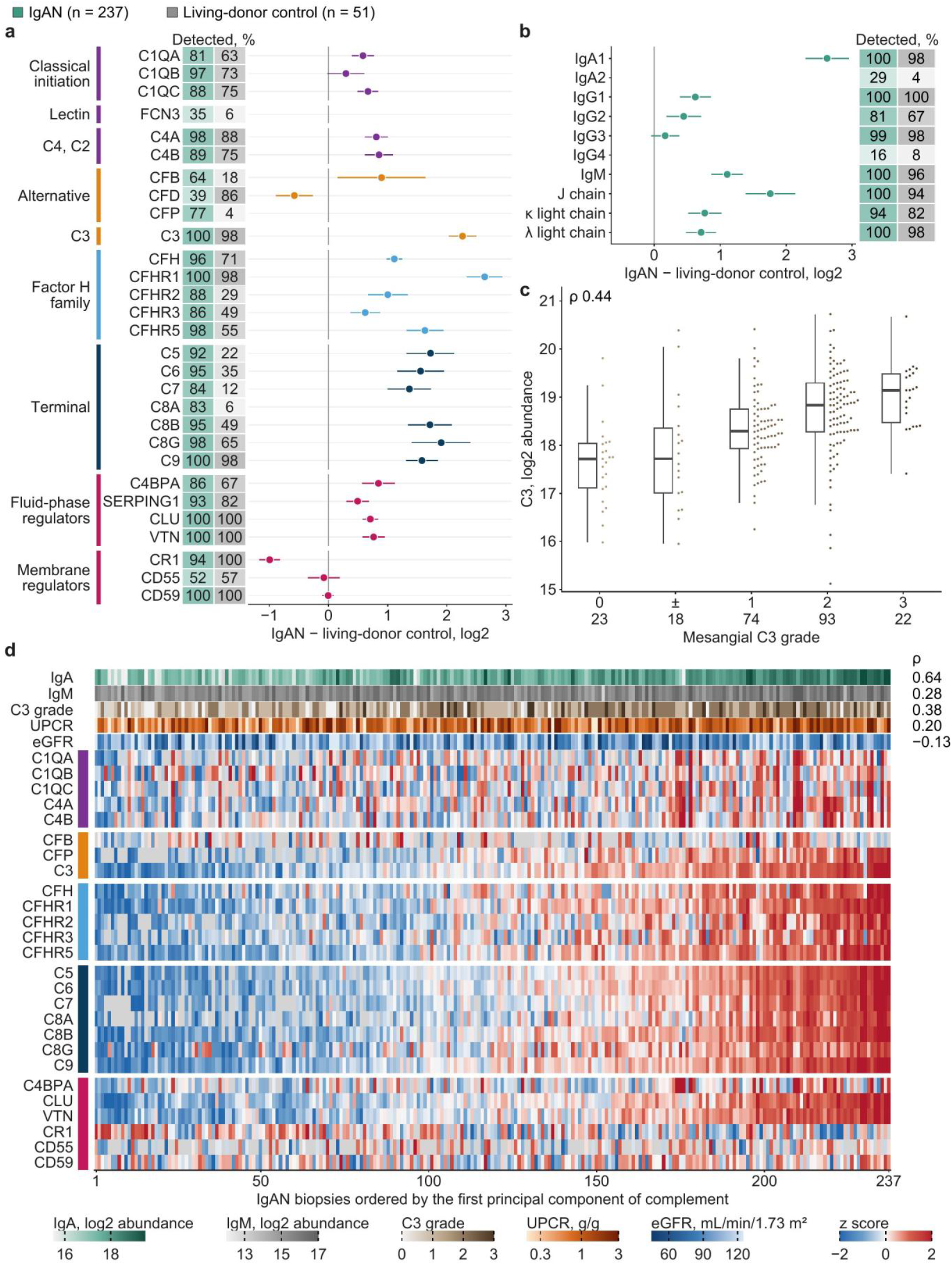
Complement proteins in IgA nephropathy glomeruli. **a**, Log2 difference in glomerular abundance between IgA nephropathy (IgAN; *n* = 237) and living-donor controls (*n* = 51) for complement proteins, grouped and colored by step of the cascade. Points show estimates adjusted for age, sex and acquisition batch, and lines show 95% CIs; the columns at left give the percentage of biopsies in each group in which each protein was detected. CFP, C8A and FCN3, detected in fewer than five controls, have no estimate. **b**, Log2 difference between IgAN and controls for immunoglobulins, with detection frequency in each group. Heavy-chain subclasses were quantified from subclass-specific peptides in a second search (Supplementary Methods); J chain was quantified in the same way, and *κ* and *λ* light chains from the primary search. IgA2 and IgG4, detected in fewer than five controls, have no estimate. **c**, Tissue C3 abundance by mesangial C3 immunofluorescence grade (*n* = 230; partial *ρ* adjusted for age). Points represent biopsies; boxes show medians and interquartile ranges. **d**, Standardized abundance (within-protein *z* score, truncated at ±2) of complement proteins in 237 IgAN biopsies ordered by the first principal component of complement composition. Tracks above show the glomerular abundance of IgA and IgM measured by mass spectrometry, the mesangial C3 immunofluorescence grade, UPCR and eGFR, and values at right give the Spearman correlation of each track with the ordering. Gray indicates proteins not detected; no values were imputed. eGFR, estimated glomerular filtration rate; UPCR, urine protein-to-creatinine ratio.

**Table 1.** Characteristics of patients with IgA nephropathy by UPCR and eGFR at biopsy.

|  | IgA nephropathy |  |  |  |  |  |
|  |  | eGFR ≥60 |  | eGFR <60 |  |  |
| Characteristic | All | UPCR <1 | UPCR ≥1 | UPCR <1 | UPCR ≥1 | Living-donor control |
|---|---|---|---|---|---|---|
| Biopsies, *n* | 237 | 125 | 84 | 14 | 13 | 51 |
| Age, years | 37 (28–48) | 34 (27–45) | 37 (28–45) | 51 (44–59) | 51 (46–62) | 50 (44–56) |
| Female sex, *n*/*N* (%) | 135/237 (57) | 65/125 (52) | 56/84 (67) | 4/14 (29) | 10/13 (77) | 32/51 (63) |
| Hypertension, *n*/*N* (%) | 67/231 (29) | 29/122 (24) | 22/83 (27) | 9/14 (64) | 7/11 (64) | — |
| RAS blockade, *n*/*N* (%) | 87/237 (37) | 41/125 (33) | 30/84 (36) | 8/14 (57) | 8/13 (62) | — |
| eGFR, mL/min/1.73 m<sup>2</sup> | 99.7 (79.1–114.9) | 105.5 (84.9–115.6) | 103.1 (84.3–116.0) | 51.9 (48.7–54.3) | 46.5 (41.0–52.7) | — |
| ≥90, *n*/*N* (%) | 144/237 (61) | 87/125 (70) | 57/84 (68) | 0/14 (0) | 0/13 (0) | — |
| 60–89, *n*/*N* (%) | 66/237 (28) | 38/125 (30) | 27/84 (32) | 0/14 (0) | 0/13 (0) | — |
| <60, *n*/*N* (%) | 27/237 (11) | 0/125 (0) | 0/84 (0) | 14/14 (100) | 13/13 (100) | — |
| UPCR, g/g | 0.88 (0.49–1.48) | 0.54 (0.37–0.76) | 1.60 (1.21–2.55) | 0.68 (0.46–0.80) | 1.91 (1.19–3.40) | — |
| <0.5, *n*/*N* (%) | 61/236 (26) | 55/125 (44) | 0/84 (0) | 6/14 (43) | 0/13 (0) | — |
| 0.5 to <1, *n*/*N* (%) | 78/236 (33) | 70/125 (56) | 0/84 (0) | 8/14 (57) | 0/13 (0) | — |
| ≥1, *n*/*N* (%) | 97/236 (41) | 0/125 (0) | 84/84 (100) | 0/14 (0) | 13/13 (100) | — |
| Serum C3, mg/dL | 107 (94–123) | 106 (90–120) | 110 (97–131) | 116 (101–123) | 96 (91–122) | — |
| Global glomerulosclerosis, % | 10.2 (3.9–21.7) | 8.3 (2.2–16.7) | 11.1 (6.1–24.4) | 29.8 (18.9–44.0) | 19.0 (4.3–40.0) | — |
| Oxford M1, *n*/*N* (%) | 51/186 (27) | 20/101 (20) | 25/67 (37) | 3/9 (33) | 3/9 (33) | — |
| Oxford E1, *n*/*N* (%) | 39/186 (21) | 10/101 (10) | 23/67 (34) | 2/9 (22) | 4/9 (44) | — |
| Oxford S1, *n*/*N* (%) | 119/186 (64) | 58/101 (57) | 48/67 (72) | 7/9 (78) | 6/9 (67) | — |
| Oxford T1–T2, *n*/*N* (%) | 22/186 (12) | 7/101 (7) | 8/67 (12) | 3/9 (33) | 4/9 (44) | — |
| Oxford C1–C2, *n*/*N* (%) | 28/230 (12) | 17/122 (14) | 8/82 (10) | 1/14 (7) | 2/11 (18) | — |
| Mesangial C3 grade ≥2, *n*/*N* (%) | 115/230 (50) | 63/122 (52) | 39/82 (48) | 10/14 (71) | 3/11 (27) | — |

Values are median (interquartile range) or *n*/*N* (%), where *N* is the number of patients with the measurement; UPCR is in g/g and eGFR in mL/min/1.73 m<sup>2</sup>. UPCR was not available for one patient, who is included in the All column only; serum C3 was available for 221 patients and the proportion of globally sclerosed glomeruli for 230. eGFR was calculated with the 2021 CKD-EPI creatinine equation. RAS blockade denotes an angiotensin-converting-enzyme inhibitor or angiotensin-receptor blocker at biopsy. Mesangial C3 immunofluorescence was graded 0, trace, 1+, 2+ or 3+. Living-donor controls: 51 biopsies, one from each of 51 donors. eGFR, estimated glomerular filtration rate; UPCR, urine protein-to-creatinine ratio; RAS, renin–angiotensin system; Oxford M, E, S, T and C, mesangial and endocapillary hypercellularity, segmental sclerosis, tubular atrophy/interstitial fibrosis and crescents.

### 3.2 Different proteins are associated with proteinuria and with reduced eGFR

Of the 2,066 proteins in the screen, 88 were associated with UPCR and 35 with eGFR (Figure 2a,b). Higher UPCR was accompanied by more fibronectin, fibrinogen and transglutaminase 2 and by less of the podocyte slit-diaphragm and polarity proteins, including nephrin; among complement proteins, C4b-binding protein (partial *ρ* 0.41), CR1 (−0.38) and C4A (0.37) ranked among the ten strongest associations (Table 2). Lower eGFR, by contrast, was accompanied mainly by matrix and complement proteins: collagen XVIII ranked first (−0.35), with the matrix proteins MFG-E8 and fibulin-3 also higher, C9 eighth (−0.26) and C3 further down the list (−0.23). The two sets of complement proteins hardly overlapped: C3, C9 and the factor H-related proteins were not associated with UPCR, nor C4, C4b-binding protein and C1q with eGFR (Figure 2c).

**Figure 2.**
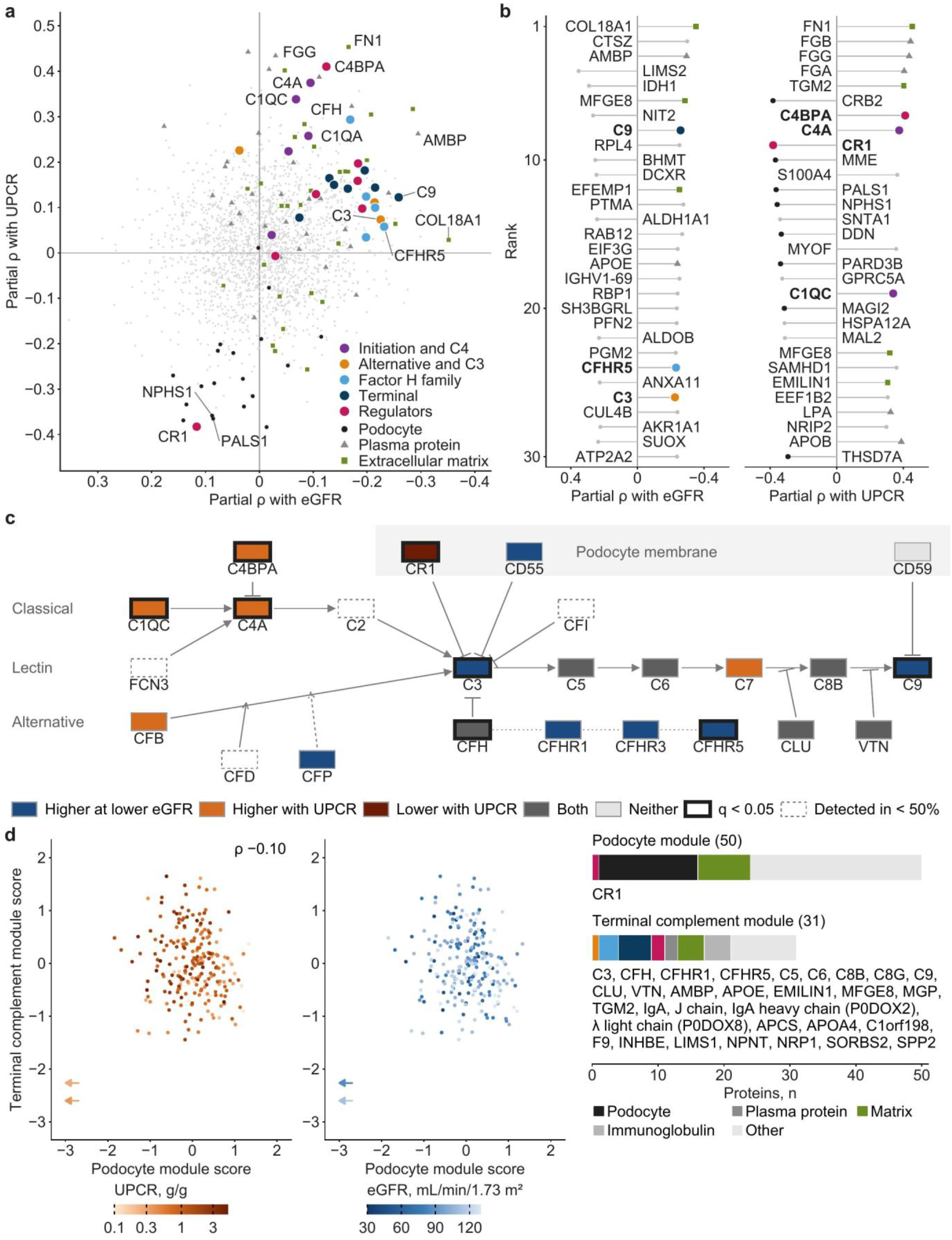
Proteins associated with proteinuria and with reduced kidney function. **a**, Partial correlation of each of 2,066 proteins with eGFR (adjusted for UPCR) plotted against its partial correlation with UPCR (adjusted for eGFR) in the primary model. Complement proteins are colored by step of the cascade, and podocyte, plasma and extracellular matrix proteins are indicated by symbol; labels mark complement proteins with *q* < 0.05 and six other proteins. **b**, The 30 proteins most strongly associated with each measure; complement proteins are shown in bold. **c**, Components of the complement cascade colored by their association with UPCR and eGFR in the primary model (*P* < 0.05); thick borders indicate *q* < 0.05, and dashed boxes indicate proteins detected in fewer than half of the biopsies. **d**, Scores of the podocyte module and the terminal complement module for each patient (*n* = 236; Spearman *ρ*), colored by UPCR (left) and eGFR (right), with the protein composition of each module; complement proteins are colored by step as in Figure 1. Two patients outside the plotted range (−3 to 2) are drawn as arrows at the edge.

**Table 2.** Complement proteins associated with UPCR and eGFR in IgA nephropathy.

|  |  | Primary model |  | + Oxford MEST-C and C3 grade |  |
| Protein | Rank | Partial *ρ* (95% CI) | *n* | Partial *ρ* (95% CI) | *n* |
|---|---|---|---|---|---|
| *UPCR, adjusted for eGFR* |  |  |  |  |  |
| C4b-binding protein (C4BPA) | 7 | 0.41 (0.28 to 0.52)<sup>*</sup> | 198 | 0.37 (0.22 to 0.50) | 162 |
| C4A | 8 | 0.37 (0.25 to 0.48)<sup>*</sup> | 224 | 0.30 (0.15 to 0.43) | 182 |
| Complement receptor 1 (CR1) | 9 | −0.38 (−0.49 to −0.26)<sup>*</sup> | 214 | −0.37 (−0.50 to −0.23) | 174 |
| C1q C chain (C1QC) | 19 | 0.34 (0.21 to 0.46)<sup>*</sup> | 201 | 0.27 (0.12 to 0.41) | 167 |
| Factor H (CFH) | 33 | 0.29 (0.16 to 0.41)<sup>*</sup> | 219 | 0.19 (0.03 to 0.33) | 177 |
| *eGFR, adjusted for UPCR* |  |  |  |  |  |
| C9 | 8 | −0.26 (−0.38 to −0.13)<sup>*</sup> | 229 | −0.21 (−0.35 to −0.06) | 186 |
| Factor H-related protein 5 (CFHR5) | 24 | −0.23 (−0.35 to −0.10)<sup>*</sup> | 225 | −0.21 (−0.35 to −0.06) | 182 |
| C3 | 26 | −0.23 (−0.35 to −0.10)<sup>*</sup> | 229 | −0.23 (−0.37 to −0.08) | 186 |
| Factor H-related protein 3 (CFHR3) | 78 | −0.20 (−0.33 to −0.06) | 199 | −0.26 (−0.41 to −0.10) | 159 |
| Clusterin (CLU) | 80 | −0.18 (−0.31 to −0.05) | 229 | −0.13 (−0.27 to 0.02) | 186 |
| Vitronectin (VTN) | 85 | −0.18 (−0.31 to −0.05) | 229 | −0.15 (−0.29 to 0.002) | 186 |
| Factor H (CFH) | 120 | −0.17 (−0.30 to −0.03) | 219 | −0.19 (−0.34 to −0.04) | 177 |

Partial Spearman correlations in IgA nephropathy. The primary model was adjusted for age, sex, acquisition batch, the proportion of globally sclerosed glomeruli and the other clinical measure (eGFR for UPCR, log[1 + UPCR] for eGFR), and the second model additionally for the Oxford MEST-C scores and mesangial C3 grade; rank is the position by *P* among the 2,066 proteins of the screen. CI, confidence interval; eGFR, estimated glomerular filtration rate; UPCR, urine protein-to-creatinine ratio.
<sup>\*</sup>*q*<0.05 (Benjamini–Hochberg false discovery rate across the 4,132 tests of the screen).

Clustering of the proteome without any clinical information separated the two groups in part (Figure 2d). CR1 fell into a 50-protein module with 15 other podocyte proteins and glomerular basement membrane proteins (the podocyte module), whose score was lower with higher UPCR (*ρ* −0.34) and unrelated to eGFR. C3, C5, C6, C8*β*, C8*γ*, C9, clusterin, vitronectin, factor H and factor H-related proteins 1 and 5 fell into one module with IgA (the terminal complement module), whose score was higher with lower eGFR (*ρ* −0.23) and also with higher UPCR (*ρ* 0.25); the association with UPCR came mainly from members such as transglutaminase 2, MFG-E8 and factor H, whereas C3, C9 and the factor H-related proteins were not associated with UPCR. The two scores were uncorrelated (*ρ* −0.10), so podocyte loss and complement deposition varied independently between patients. The Oxford MEST-C scores and the mesangial C3 grade did not account for the associations in Table 2, except those of vitronectin and clusterin with eGFR.

### 3.3 Loss of CR1 from podocytes

Among the complement proteins associated with proteinuria, only CR1 was lower with higher UPCR, and CR1 is synthesized within the glomerulus rather than recruited from the circulation. Podocyte proteins were lower with higher UPCR (17 of 18; Figure 3a), and CR1 correlated with nephrin (*ρ* 0.63). The loss of CR1, however, went beyond what podocyte loss alone would explain. After adjustment for nine other podocyte proteins, CR1 remained associated with UPCR (−0.22; −0.35 to −0.09), and the ratio of CR1 to 11 of 12 podocyte proteins was lower with higher UPCR (*ρ* −0.21 to −0.34; Supplementary Table S2).

**Figure 3.**
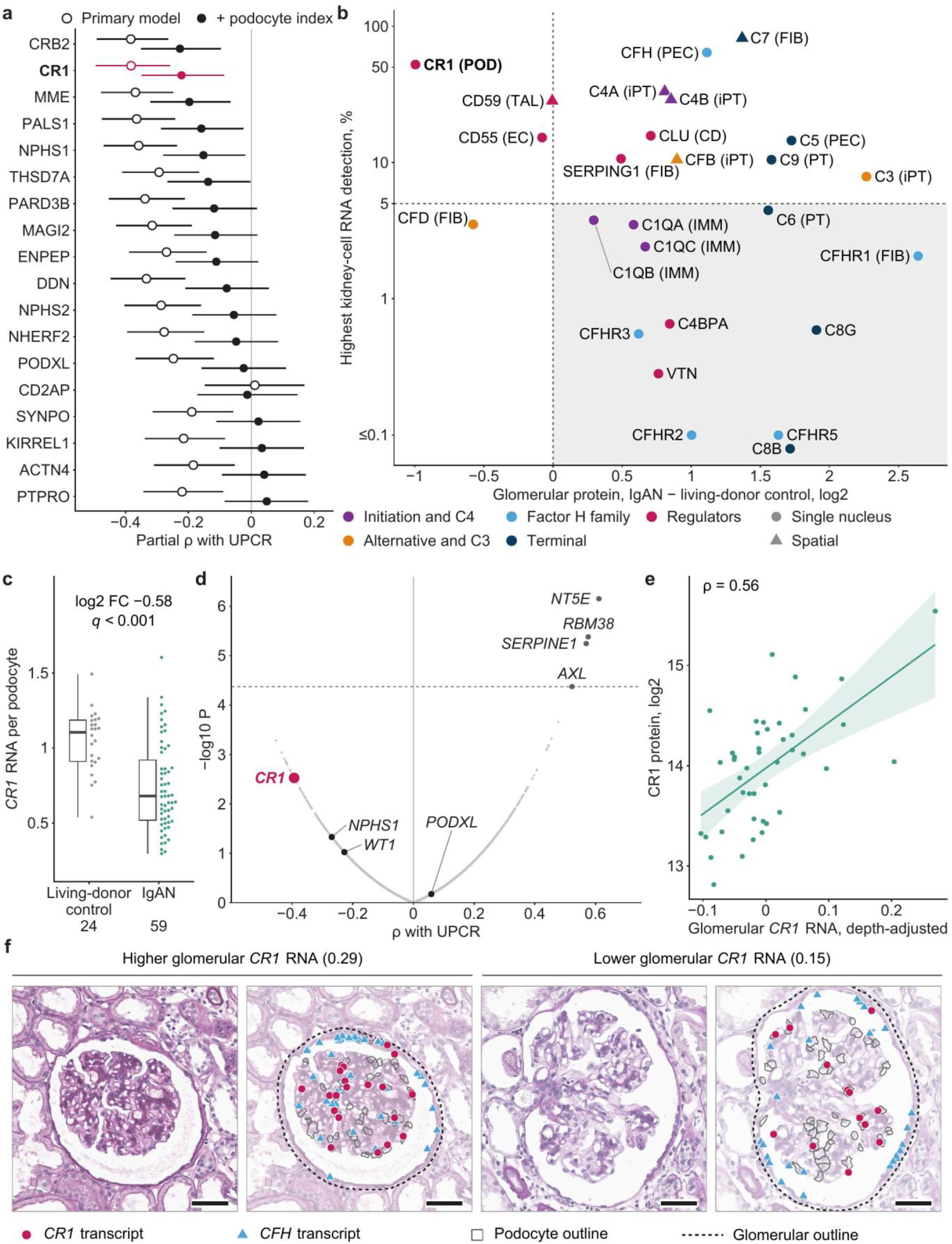
CR1 and podocyte proteins, and kidney cell expression of complement proteins. **a**, Partial correlation of CR1 and 17 other podocyte proteins with UPCR in the primary model (open circles) and after adjustment for the abundance of nine podocyte proteins, excluding the protein shown (filled circles), with 95% CIs (164 to 229 biopsies). **b**, Log2 difference in glomerular abundance between IgAN and controls for complement proteins plotted against the highest proportion of kidney parenchymal cells expressing the corresponding transcript, from single-nucleus RNA sequencing (circles) or spatial transcriptomics (triangles); colors indicate the step of the cascade. Labels give the cell type with the highest detection when this is at least 2%, and values below 0.1% are shown at 0.1%; the shaded area contains proteins increased in IgAN glomeruli and expressed by fewer than 5% of cells of every kidney cell type. **c**, CR1 RNA per podocyte (mean ln(1 + counts per 10,000)) in living-donor controls (*n* = 24) and IgAN (*n* = 59), in participants with at least 20 podocytes; points represent participants, boxes show medians and interquartile ranges, and the log2 fold change and *q* are from DESeq2. **d**, Partial correlation of podocyte pseudobulk expression of 3,607 genes with UPCR in 59 patients with IgAN, adjusted for age, sex, eGFR and transcript depth, plotted against −log10 *P*; the dashed line marks *q* = 0.05, and CR1, podocyte marker genes and genes with *q* < 0.05 are labeled. **e**, Glomerular CR1 RNA, adjusted for transcript depth, plotted against CR1 protein in the same biopsy (*n* = 44 of 45 with CR1 protein detected; Spearman *ρ*); the line shows a linear fit with 95% confidence band. **f**, Periodic acid–Schiff sections of glomeruli from two patients with higher and lower glomerular CR1 RNA (mean ln(1 + counts per 10,000) above each pair), shown without and with CR1 and factor H transcripts, podocyte outlines and glomerular outlines. Scale bars, 50 µm. CD, collecting duct; EC, endothelial cell; FIB, fibroblast; IMM, immune cell; iPT, injured proximal tubule; PEC, parietal epithelial cell; POD, podocyte; PT, proximal tubule; TAL, thick ascending limb.

The RNA measurements placed this change in podocytes. CR1 transcripts were detected in 52% of podocyte nuclei, more than in any other kidney cell type, whereas factor H-related proteins 2, 3 and 5, vitronectin and C4b-binding protein were transcribed by fewer than 2% of the nuclei of any cell type, pointing to a circulating origin (Figure 3b). In spatial transcriptomics, podocyte CR1 RNA was lower in IgAN than in controls (log_2_ fold change, −0.58; Figure 3c), as in membranous nephropathy, minimal change disease and diabetic kidney disease (Supplementary Figure S2). Podocyte factor H RNA, in contrast, was higher in IgAN than in controls (2.23), more than in diabetic kidney disease (1.18) and unlike membranous nephropathy or minimal change disease, so the podocytes that lost CR1 expressed more of the soluble regulator (Supplementary Figure S2). Within IgAN, podocyte CR1 RNA fell as UPCR rose (*ρ* −0.39), more strongly than most podocyte genes, nephrin and WT1 among them (Figure 3d). Glomerular CR1 RNA correlated with CR1 protein in the same biopsy (*ρ* 0.56; Figure 3e), and in tissue sections CR1 transcripts lay within podocyte outlines (Figure 3f).

### 3.4 Complement across clinical categories

Across the clinical categories used for treatment decisions, patients with a UPCR of at least 1 g/g had lower CR1 (log_2_ difference, −0.36) and higher C4b-binding protein (0.67) and C4A (0.50) than those below 1 g/g, with no difference in C3 (0.07) (Figure 4a; Supplementary Table S3). C3 and C9 were higher in lower eGFR categories, as was factor H-related protein 3 after adjustment for UPCR, and CR1 was slightly lower (Figure 4b). Of the patients with low CR1 and high C4b-binding protein, 70% had a UPCR of at least 1 g/g, against 22% of those with the opposite combination (Figure 4c).

**Figure 4.**
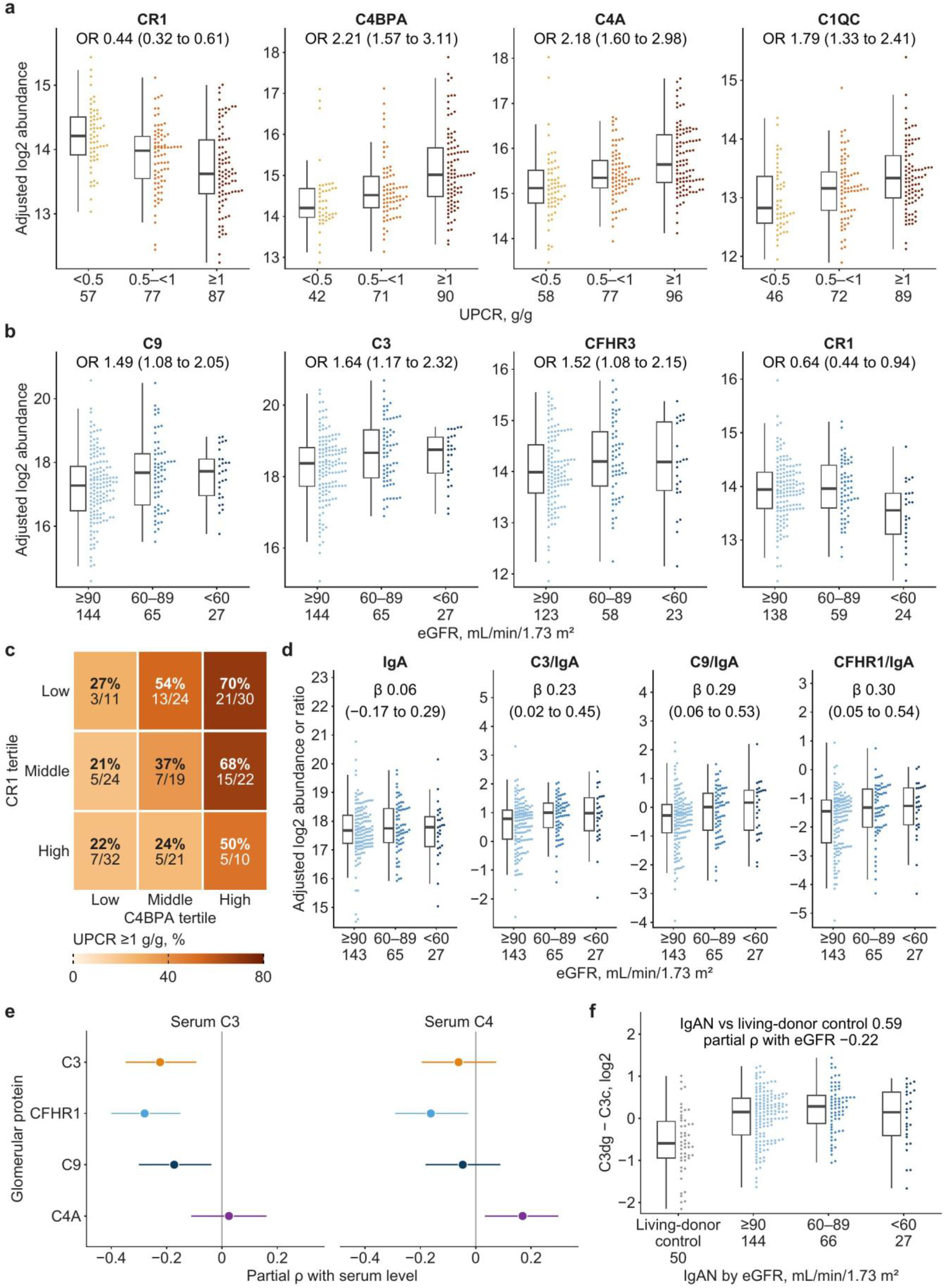
Complement proteins across clinical categories. **a**, CR1, C4b-binding protein (C4BPA), C4A and C1q (C1QC) by UPCR category. **b**, C9, C3, factor H-related protein 3 (CFHR3) and CR1 by eGFR category. Values are adjusted for age, sex, batch and the other clinical measure; points represent biopsies, boxes show medians and interquartile ranges, numbers below give biopsies per category, and odds ratios (95% CI) are per standard deviation for a higher UPCR or lower eGFR category. **c**, Percentage of patients with UPCR of at least 1 g/g (events/patients) in each combination of CR1 and C4b-binding protein tertiles, among the 193 patients with both proteins detected. **d**, IgA and the log2 ratios of C3, C9 and factor H-related protein 1 to IgA by eGFR category, on one vertical scale; values are adjusted as in **a** and **b**, numbers below give biopsies per category among the 235 patients with IgA detected and UPCR recorded, and the estimate (95% CI) is the log2 difference per lower eGFR category, adjusted for age, sex and batch. **e**, Partial correlations of glomerular C3, factor H-related protein 1, C9 and C4A with serum C3 and C4, adjusted for age, sex and batch (215 to 221 patients); lines show 95% CIs. **f**, Difference between the C3dg-region and C3c-region peptides (log2) in living-donor controls and in IgAN by eGFR category; a higher value indicates more cleaved C3. Values are not adjusted, and numbers below give biopsies per group; the IgAN–control difference (adjusted for age, sex and batch) and the partial *ρ* from the primary model are from Supplementary Table S3b.

The relation between complement and IgA also differed between the two clinical measures. Across eGFR categories the amount of glomerular IgA did not change (log_2_ difference per category, 0.06; −0.17 to 0.29), yet the ratios of C3, C9 and factor H-related protein 1 to IgA increased with each lower category (0.23, 0.29 and 0.30; Figure 4d). Patients with lower kidney function thus carried a similar amount of IgA but more complement in proportion to IgA. In keeping with consumption of complement within the glomerulus, tissue C3 and factor H-related protein 1 were higher in patients whose serum C3 was lower (*ρ* −0.22 and −0.28), whereas C4A was higher in those whose serum C4 was higher (0.17; Figure 4e), as expected if C4 is carried in from plasma.

The peptides also showed how far the deposited C3 had been cleaved. The C3dg region, which remains bound to tissue after C3b is cleaved, was more abundant relative to the released C3c region in IgAN than in controls (log_2_ difference, 0.59; 0.36 to 0.82; Figure 4f), and a smaller proteomic series also found more peptides of this region in IgAN glomeruli [36]. Within IgAN, this ratio was higher with lower eGFR (partial *ρ* −0.22), in the same direction as the ratios of complement to IgA, so the deposits of patients with reduced kidney function held more cleaved C3 (Supplementary Table S3).

### 3.5 Immunoglobulins associated with each group of complement proteins

The two groups of complement proteins were also accompanied by different immunoglobulins (Figure 5). C9 correlated more closely with IgA than with IgM (*ρ* 0.55 and 0.23), and IgA fell into the terminal complement module, whereas C4A correlated more closely with IgM than with IgA (0.54 and 0.26). J chain, which joins both polymeric IgA and IgM, followed both, but its correlation with the terminal complement module remained after adjustment for IgM (partial *ρ* 0.30) and disappeared after adjustment for IgA1 (0.07; Supplementary Data 1), so the IgA1 accompanying terminal complement was largely polymeric. C4A, C4b-binding protein and C1q rose with UPCR together with the large plasma proteins fibrinogen and *α*_2_-macroglobulin. After adjustment for these plasma proteins the associations of C4A and C4b-binding protein with UPCR were weaker but persisted (0.20 and 0.27; Supplementary Table S2), so part of this C4 accumulated beyond what plasma leakage accounted for.

**Figure 5.**
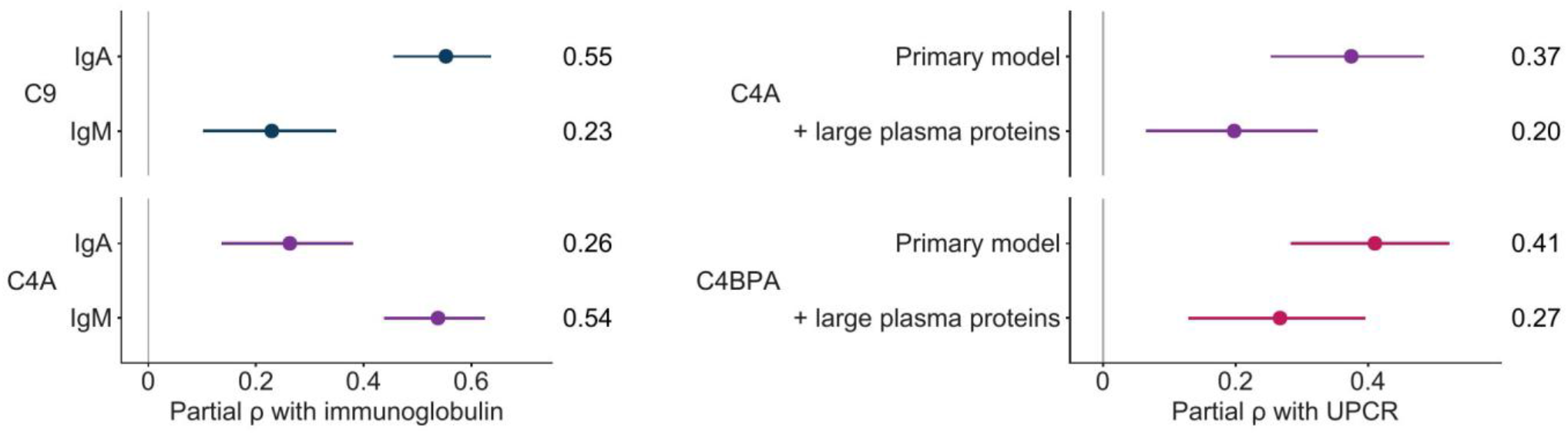
Immunoglobulin partners of glomerular complement proteins. Partial correlations, adjusted for age, sex and batch, of C9 and C4A with IgA and IgM (left), and partial correlations with UPCR of C4A and C4b-binding protein (C4BPA) in the primary model and after adjustment for large plasma proteins (right), with 95% CIs.

IgG1 showed a different pattern. IgG1 was present in every IgAN biopsy but was less increased than in diabetic kidney disease (log_2_ difference, 0.62 and 1.39; Supplementary Figure S1). Within IgAN, IgG1 correlated with IgM (*ρ* 0.38) and IgA1 (0.30) but hardly with C3 or C9 (0.05 and 0.05), and neither IgG1 nor IgG2 was associated with eGFR (Supplementary Data 1). The total amount of glomerular IgG1 thus followed the other immunoglobulins rather than the complement deposited with IgA1.

### 3.6 Glomerular complement and the course after biopsy

Of the 214 patients with follow-up (median, 9.1 years), 39 reached the primary outcome, and the two groups of proteins related to the course in different ways (Figure 6a; Supplementary Table S4). Higher glomerular C9 was associated with faster loss of eGFR (−0.46 mL/min/1.73 m^2^ per year per standard deviation; −0.80 to −0.12), whereas IgA was not (−0.25; −0.61 to 0.11), although IgA was associated with the primary outcome (hazard ratio per standard deviation, 1.47; 1.01 to 2.13). The terminal complement module score showed the same association with eGFR loss (−0.53; Figure 6b), and the 10-year cumulative incidence of the primary outcome was 8%, 14% and 31% across its tertiles (hazard ratio, 1.51; 1.06 to 2.15; Figure 6c).

**Figure 6.**
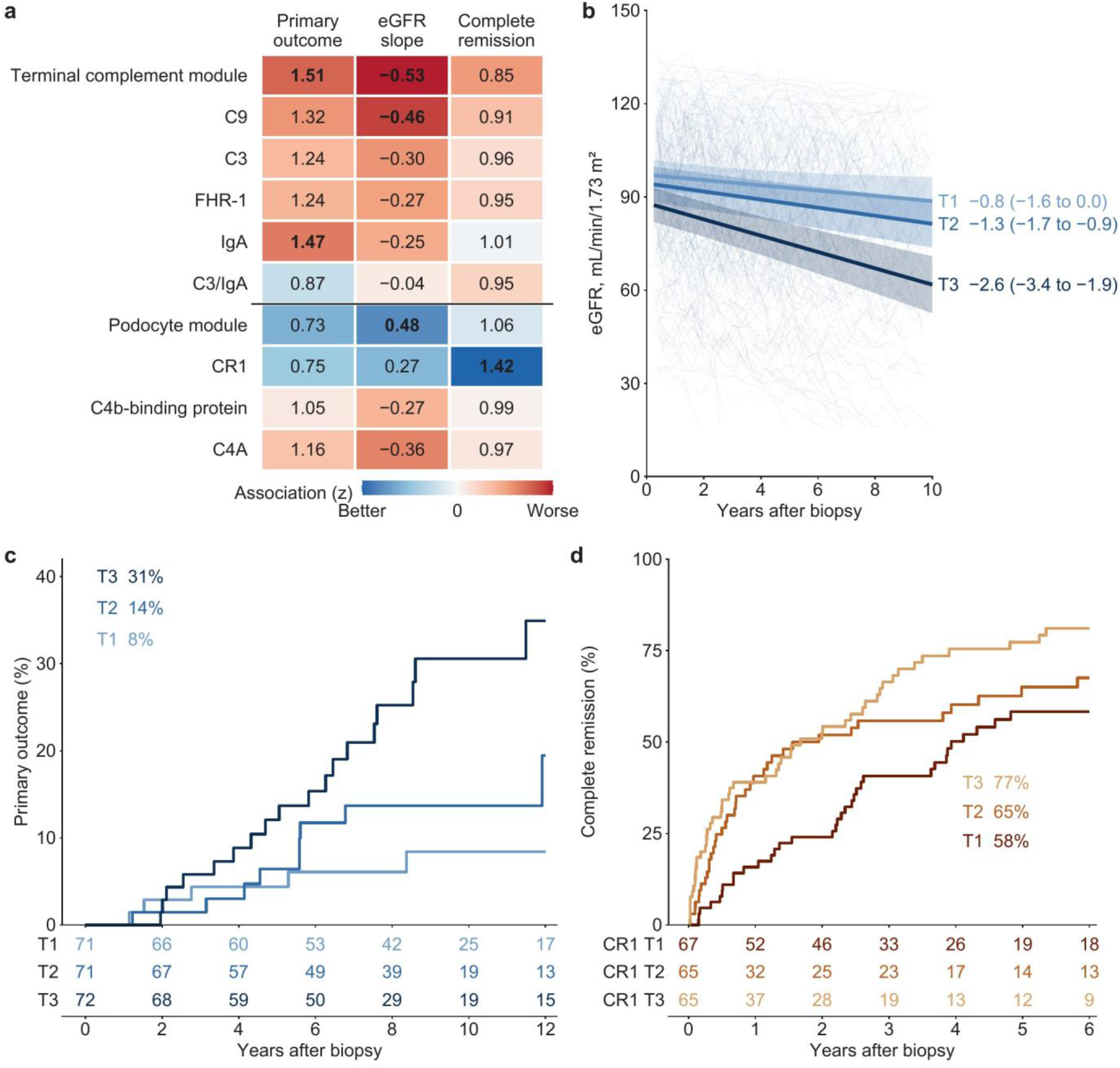
Glomerular complement and the course of IgA nephropathy after biopsy. **a**, Associations of glomerular measures, per standard deviation, with the primary kidney outcome (sustained 40% decline in eGFR or kidney failure; hazard ratio), the eGFR slope (difference, mL/min/1.73 m^2^ per year) and complete remission (hazard ratio), each adjusted for age, sex, eGFR and UPCR at biopsy. Color indicates the direction and strength of each association (red, worse course), and bold values have 95% CIs excluding the null; measures above the line belong to the eGFR-associated group and those below to the proteinuria-associated group. **b**, eGFR after biopsy by tertile (T1 to T3) of the terminal complement module score: thin lines show individual patients, and thick lines and bands show linear mixed-model means with 95% CIs; labels give the mean slope (mL/min/1.73 m^2^ per year; 95% CI); unadjusted trajectories (*n* = 213); adjusted slopes in Supplementary Table S4 (*n* = 212). **c**, Cumulative incidence of the primary outcome by the same tertiles in 214 patients (39 events); percentages give the 10-year cumulative incidence, and numbers at risk are shown below. **d**, Cumulative incidence of complete remission of proteinuria (UPCR below 0.3 g/g) by tertile of glomerular CR1 in 197 patients with a UPCR of at least 0.3 g/g at biopsy (133 remissions); percentages give the 5-year cumulative incidence. Curves stop when fewer than 10 patients remain at risk. CR1, complement receptor 1; eGFR, estimated glomerular filtration rate; FHR-1, factor H-related protein 1; UPCR, urine protein-to-creatinine ratio.

Glomerular CR1 was related to the course in a different way. Higher CR1 was associated with complete remission of proteinuria (hazard ratio, 1.42; 1.15 to 1.75): by 5 years, 58% of patients in the lowest CR1 tertile and 77% of those in the highest had reached remission (Figure 6d). This association persisted after further adjustment for the Oxford classification, blood pressure and renin–angiotensin blockade (1.39; 1.06 to 1.83), whereas the association of C9 with eGFR loss was attenuated by the same adjustment (−0.39; −0.78 to 0.00). A higher podocyte module score was also associated with slower loss of eGFR (0.48; 0.09 to 0.87).

## 4 Discussion

In IgAN glomeruli, proteinuria and reduced kidney function were accompanied by different parts of the complement system: heavier proteinuria by loss of the podocyte receptor CR1 and by early-pathway components that accompanied IgM, and lower eGFR by C3, factor H-related proteins and terminal components deposited with IgA. The two patterns held across clinical categories and related to the course after biopsy in different ways.

Immune complexes containing galactose-deficient IgA1 activate the alternative and lectin pathways [37], and factor H-related proteins 1 and 5 compete with factor H for surface-bound C3b [38]. Circulating factor H-related proteins 1 and 5 correlate with disease activity [39], and circulating factor H-related protein 5 [40], low serum C3 [41] and urinary C5b-9 [42] are associated with progressive disease; the covariation of glomerular factor H-related proteins with C3, terminal components and polymeric IgA1 is a tissue counterpart to these findings. IgG autoantibodies against galactose-deficient IgA1 are enriched in the deposits [43], and IgG1 has been found with IgA1 in every biopsy [22], as here. Proteomics measures total IgG1, which includes IgG trapped from plasma, as its detection in every control biopsy suggests, so the lack of correlation of IgG1 with C3 or C9 does not argue against autoantibodies in the immune complexes.

Inhibition of APRIL with sibeprenlimab [44] and of APRIL and BAFF with atacicept [45] lowers circulating galactose-deficient IgA1 and proteinuria, whereas inhibitors of factor B [5], C5 [7] and the C5a receptor [11] act on the cascade after immune complexes have deposited. That lower eGFR was accompanied by more complement, and more cleaved C3, on a similar amount of IgA suggests that complement activated on the deposits, the step at which complement inhibitors act, rather than the amount of IgA deposited, contributes to the loss of kidney function. Inhibitors of factor B [5] and C5 [7] nevertheless reduce proteinuria. Because the proteome was measured once, the deposits of patients with reduced kidney function may represent complement accumulated over a longer course, and the terminal complement module score also rose with proteinuria, so inhibition of the cascade could lower proteinuria early and slow the loss of eGFR later, as observed with iptacopan [6].

The association of C9 with later eGFR loss weakened after further adjustment for the Oxford scores, blood pressure and renin–angiotensin blockade, and the Oxford lesions may partly lie on the path from complement deposition to loss of filtration. Because the immunofluorescence grade captured tissue C3 only in part and did not account for most of the associations in Table 2, quantitative measurement of glomerular complement may add to the biopsy report when complement inhibition is considered.

Mesangial C4d [14] and IgM [46] deposition are associated with poor outcome in IgAN, and in focal segmental glomerulosclerosis IgM binds injured glomeruli and activates the classical pathway [47]. The rise of the early-pathway components with proteinuria, alongside other large plasma proteins, suggests that they enter glomeruli that have lost size selectivity, although the C4 that remained after adjustment for plasma proteins leaves room for classical-pathway activation on IgM.

Loss of podocyte CR1, the receptor for C3b and C4b, has been described in lupus nephritis [17], in other glomerulopathies [48] and in IgAN with impaired kidney function [18]. Podocyte depletion accompanies more severe IgAN [49], and the reduction of CR1 beyond podocyte loss points to a change within the remaining podocytes. Because CR1 is a cofactor for factor I-mediated cleavage of C3b and C4b [50], its loss may reduce the capacity of podocytes to inactivate complement fragments, which could explain why patients with less CR1 remitted more slowly. As podocytes release CR1 into the urine [51], urinary CR1 could serve as a non-invasive measure of this change.

This study has several limitations. Glomerular proteins were measured once, so the order of these changes and the clinical measures cannot be established. Follow-up came from one hospital, and treatment after biopsy was not included in the models. With 39 events the prognostic estimates are imprecise, and because the terminal module also contained plasma and matrix proteins, its association with eGFR loss may partly reflect chronic injury. Most patients had preserved kidney function, all were Korean, and Oxford scores were incomplete for 51 patients. C3 fragments were inferred from peptide regions rather than measured as intact fragments.

## 5 Conclusion

In IgAN glomeruli, heavier proteinuria was accompanied by loss of the podocyte receptor CR1 and by early-pathway components that accumulated with IgM and other large plasma proteins, and lower eGFR by C3, factor H-related proteins and terminal components deposited with polymeric IgA1, with more cleaved C3. The single C3 grade of the biopsy report does not distinguish these patterns, which may respond differently to treatments that reduce IgA production and to those that inhibit the complement cascade.

## Author contributions

S.G.H. and S.P. jointly conceived and designed the study and developed the analytical approach. S.G.H. performed the statistical and transcriptomic analyses, prepared the figures and drafted the manuscript. G.P. and H.-B.P. performed laser microdissection and mass spectrometry and processed the proteomic data, and G.P. wrote the proteomic methods. J.O. managed, organized and curated the data. D.H. supervised the proteomic analysis. H.K. and H.J.K. generated the spatial transcriptomic data, M.K., Y.S. and Y.-G.K. performed image registration of the spatial data, and J.H.J. and J.S.L. generated and processed the single-nucleus RNA-sequencing data. J.H.K., A.K., J.L., H.L., S.S.H., Y.K., J.K., J.H.L., J.P.L., J.I.P., J.T.P., J.N.A. and K.-C.M. contributed to patient enrollment and the collection of samples and clinical and pathology data. D.K.K. established the cohort and supervised the study. S.P. curated clinical data, drafted the manuscript and supervised the analyses. All authors revised the manuscript and approved the final version.

## Data Availability

Glomerular proteomic, spatial transcriptomic and clinical data are not publicly available. Single-nucleus RNA-sequencing data of the KORNERSTONE cohort will be de-posited in the Korea BioData Station (K-BDS), with access subject to approval by the principal in-vestigator.

https://kbds.re.kr/

## Acknowledgments

We thank all participants and the KORNERSTONE investigators. The biospecimens and data used for this study were provided by the Biobank of Seoul National University Hospital, a member of the Korea Biobank Network, and by the Korea National Institute of Health (KNIH) research project (project No. KBN5_A03).

## Data availability

Protein-level, peptide-level and cell-type-level summary data underlying the figures and tables are provided in Supplementary Data 1. Individual-level glomerular proteomic, spatial transcriptomic and clinical data were generated from archival biopsy tissue used for research under written consent in Korea, and neither this consent nor the approval of the Institutional Review Board of Seoul National University Hospital covers public release of individual-level data or their transfer outside Korea; these data are therefore not publicly available. Single-nucleus RNA-sequencing data of the KORNERSTONE cohort will be deposited in the Korea BioData Station (K-BDS), with access subject to approval by the principal investigator. De-identified data can be analyzed for non-commercial academic research in collaboration with the KORNERSTONE investigators after approval by the Institutional Review Board and the Biobank of Seoul National University Hospital; requests should be addressed to the corresponding authors.

## Code availability

Analysis code is available from the corresponding authors on request.

## Supplementary Methods

### Cohort and clinical data

Clinical variables came from the KORNERSTONE case report form [S1] and, for the Oxford MEST-C scores and the mesangial C3 grade, the Seoul National University Hospital IgA nephropathy registry. Each IgA nephropathy sample came from a different patient and each living-donor control sample from a different donor biopsied at implantation; eight biopsies of donor kidneys taken 9 or 11 days after transplantation were excluded. Age and sex of the controls are those of the donors. eGFR was calculated with the 2021 CKD-EPI equation [S2] from the serum creatinine measured at biopsy. Global glomerulosclerosis and the mesangial C3 grade were available for 230 patients, all five Oxford scores for 186 and UPCR for 236. C3 grades of 0, trace, 1+, 2+ and 3+ were coded 0, 0.5, 1, 2 and 3.

### Laser microdissection and sample preparation

Formalin-fixed, paraffin-embedded tissue was sectioned at 10 µm onto polyethylene naphthalate membrane slides (Thermo Fisher Scientific, LCM0522), deparaffinized in Neo-Clear (Merck Millipore) and rehydrated through graded ethanol. Ten non-sclerosed glomeruli per biopsy were captured on a PALM MicroBeam system (Carl Zeiss Microscopy) at 10× magnification and collected by the hanging-drop method into 40% dimethyl sulfoxide; the captured area per sample had a median of 201,951 µm^2^ in IgA nephropathy and 195,138 µm^2^ in controls. IgA nephropathy sections were prepared on three dates and control sections on a separate date. Tissue was lysed and reduced in 15 µL of 50 mM triethylammonium bicarbonate with 0.01% n-dodecyl-*β*-D-maltoside and 5 mM dithiothreitol at 70 °C for 40 min in a modified one-pot protocol [S3], alkylated with iodoacetamide, and digested with Trypsin/Lys-C Mix (200 ng, 18 h) followed by trypsin (20 ng, 2 h) at 37 °C; iRT peptides were added before injection.

### Liquid chromatography–tandem mass spectrometry

Each sample was injected once on a Vanquish Neo UHPLC system coupled to an Orbitrap Exploris 480 mass spectrometer (Thermo Fisher Scientific), with a PepMap Neo C18 trap cartridge and an Aurora Elite TS C18 column (15 cm × 75 µm, 1.7 µm; IonOpticks) at 400 nL/min and a 40-min run (5% to 28% B over 25 min and to 45% B over 9 min). Data-independent acquisition used full MS at *m*/*z* 350–1,400 (resolution 120,000) and 23 isolation windows of 20 *m*/*z* covering *m*/*z* 350–800 (higher-energy collisional dissociation at 30%, resolution 15,000). Samples were acquired in eight batches, each containing IgA nephropathy and control samples; 18 IgA nephropathy samples came from a repeat acquisition, and one run per participant was used.

### Database search and protein quantification

Raw files were processed in Spectronaut 21.0 (Biognosys) [S4] with the library-free directDIA+ workflow against the UniProtKB/Swiss-Prot human proteome (20,432 reviewed entries), a universal contaminant database and the iRT protein, with trypsin specificity, up to two missed cleavages, carbamidomethylation of cysteine as a fixed and methionine oxidation and N-terminal acetylation as variable modifications. Precursor and protein false discovery rates were controlled at 1%. Protein groups were quantified from the three most intense peptides without cross-run normalization or imputation, log_2_-transformed and median-normalized within each sample; after removal of contaminant and iRT groups, 4,230 human protein groups remained. Epidermal and hair keratins, the usual contaminants of microdissected samples, were removed with the contaminant database, except for one hair keratin group.

The protein group of a full-length IgA2 heavy-chain sequence that includes a variable region (P0DOX2) absorbed the IgA2 constant-region entry (P01877) and correlated with the IgA1 heavy-chain group (P01876; *ρ* 0.96), consistent with quantification from shared constant-region peptides; P0DOX2 was treated as a second IgA heavy-chain group, and P01876 is referred to as IgA.

### Immunoglobulin subclasses

The raw files were searched again with the same settings against the human proteome with isoforms, from which full-length immunoglobulin sequences (P0DOX entries) were removed, so that constant-region peptides were assigned to IgA1, IgA2, IgG1–IgG4, IgM and J chain. Each was quantified from the peptides unique to that chain (9 for IgA1, 8 for IgA2, 5, 5, 4 and 3 for IgG1–IgG4, 24 for IgM and 8 for J chain) as the mean log_2_ abundance of the three most intense, and was considered detected when at least one unique peptide was quantified. Because peptides differ in ionization efficiency, IgA2 relative to IgA1 was compared between patients and not read as an absolute proportion. The same quantification was applied to the other diagnoses in Supplementary Figure S1.

### Peptides of complement activation fragments

Peptides of C3 and C4 (C4A and C4B) from the primary search were placed on the precursor sequence and assigned to the fragments defined in UniProt: C3a (residues 672–748), C3dg (955–1303) and C3c (23–667, 749–954 and 1321–1663) for C3, and C4d (957–1336) and C4c (20–675, 757–956, 1337–1446 and 1454–1744) for C4. Peptides crossing a fragment boundary or shared with another protein were excluded. Each peptide detected in at least half of the IgA nephropathy samples was log2-transformed, normalized as for proteins and centered, and a fragment value was the mean of at least two of its peptides. Because C3dg and C4d remain bound to tissue after cleavage of C3b and C4b whereas C3c and C4c are released, the differences C3dg − C3c and C4d − C4c were used as indices of cleavage of deposited C3 and C4.

## Statistical analysis

Partial Spearman correlations were obtained by correlating the residuals of the ranked variables regressed on the ranked covariates, with Fisher-transformed 95% confidence intervals; UPCR entered as log(1 + UPCR), and the false discovery rate was controlled by the Benjamini–Hochberg procedure [S5]. The large plasma protein covariate was the mean standardized abundance of the fibrinogen *α*, *β* and *γ* chains and *α*2-macroglobulin, and the podocyte protein covariate that of podocalyxin, synaptopodin, podocin, CD2-associated protein, *α*-actinin-4, MAGI2, KIRREL1, CRB2 and PALS1. Ratios between proteins were differences of log2 abundances. Category differences were estimated by linear regression on the category, age, sex and batch with HC3 standard errors [S6], and proportional-odds regression gave the odds of a higher category per standard deviation of protein abundance with the primary-model covariates. Co-expression modules were built from the 1,213 proteins detected in at least 90% of biopsies, residualized for age, sex and batch, by average-linkage clustering of Spearman distances cut at 0.75, leaving clusters of fewer than 15 proteins unassigned; module scores were the mean standardized abundance of the members. Each diagnosis with at least nine samples was compared with the 51 living-donor control samples by the same regression when a protein was detected in at least five control and three disease samples.

### Single-nucleus and spatial transcriptomics

The 115 single-nucleus samples that passed quality control comprised 31 participants with IgA nephropathy, 27 with membranous nephropathy, 19 with focal segmental glomerulosclerosis, 15 with minimal change disease, eight with diabetic kidney disease and 15 nephrectomy controls, analyzed with Cell Ranger and Scanpy. Spatial transcriptomics used the 5,101-probe panel (Xenium Prime 5K with 100 added kidney genes) [S7], with cell types labeled jointly with the single-nucleus cohort. Pseudobulk counts per participant and cell type [S8] were compared with DESeq2 [S9], and a cell type was considered to express a gene when at least 5% of its cells contained a transcript. Glomeruli were defined by density-based clustering of podocytes, mesangial cells and parietal epithelial cells. In 59 patients with at least 20 podocytes, each of 3,607 podocyte genes was related to UPCR with age, sex, eGFR and transcript depth as covariates, and in 45 biopsies with both measurements glomerular RNA was correlated with protein abundance. A pathologist outlined glomeruli on the registered periodic acid–Schiff section for the images shown.

### Follow-up and kidney outcomes

Laboratory results after biopsy were extracted from the Seoul National University Hospital laboratory system. eGFR was calculated from each serum creatinine value with the 2021 CKD-EPI equation, the age at the draw and sex, using the median creatinine of each day. A threshold was reached at the first draw from 3 months after biopsy that all draws over at least the next 28 days confirmed; an eGFR below 15 mL/min/1.73 m^2^ was also counted when that value ended the follow-up or was followed by a value above baseline. Kidney failure was the start of peritoneal dialysis, hemodialysis or kidney transplantation recorded in the hospital records, or an eGFR below 15 mL/min/1.73 m^2^ reached in this way, whichever came first; a hemodialysis stopped after recovery of kidney function was not counted. Complete remission was the first UPCR below 0.3 g/g among patients with a UPCR of at least 0.3 g/g at biopsy. Glomerular measures were residualized on batch and standardized. Cox and mixed models were adjusted for age, sex, eGFR and log(1 + UPCR) at biopsy, and further for the Oxford MEST-C scores, mean arterial pressure and renin–angiotensin blockade in complete cases; the chronic eGFR slope from 3 months to 10 years was estimated with a linear mixed model with random intercepts and slopes.

## Software

Analyses used Python 3 (pandas, NumPy, SciPy, statsmodels) and R (DESeq2, ggplot2).

---

**Supplementary Figure S1.**
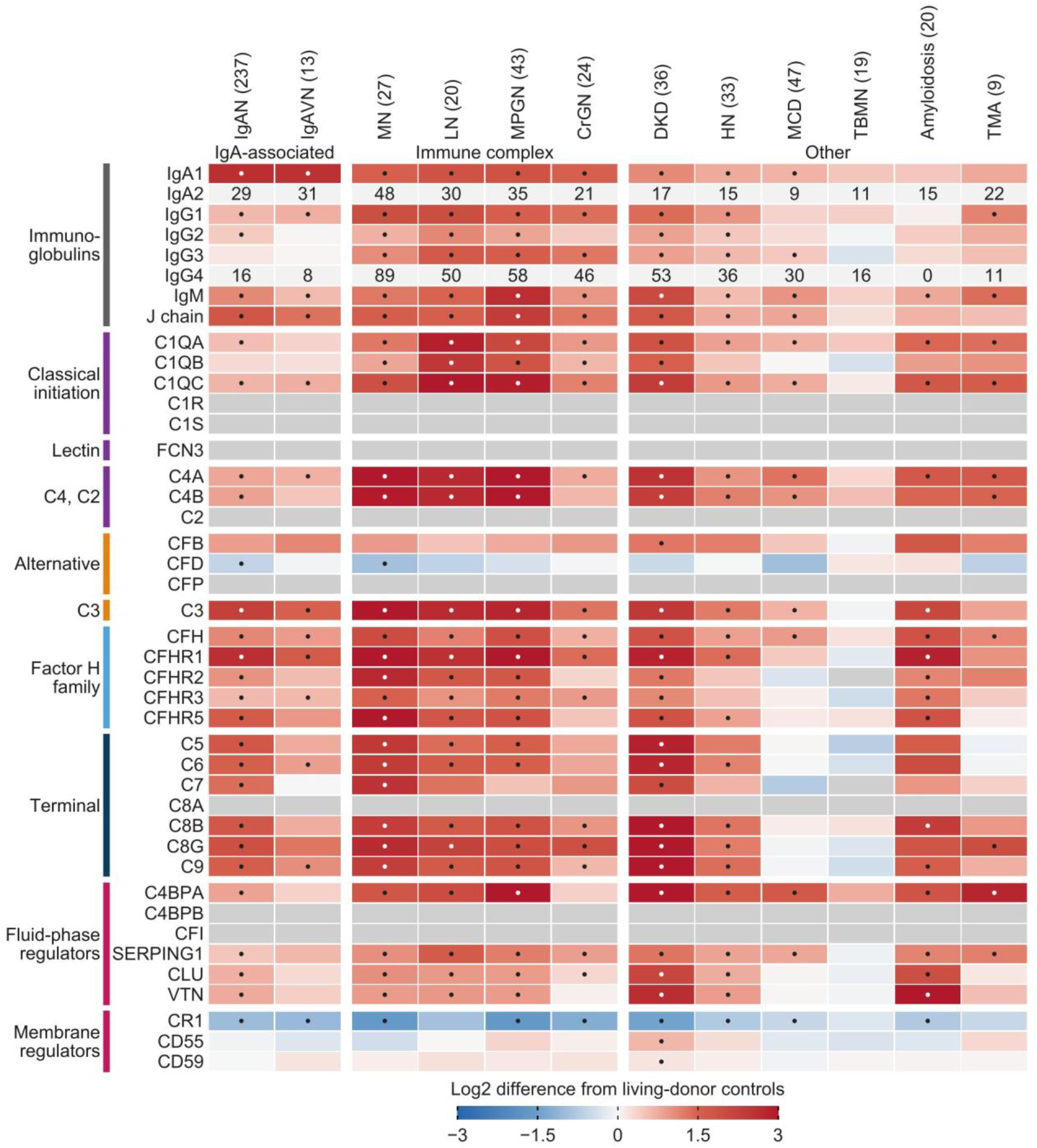
Glomerular immunoglobulins and complement proteins in IgA nephropathy and other glomerular diseases. Log2 difference in glomerular abundance between each diagnosis and living-donor controls (51 samples) for immunoglobulin chains (top) and complement proteins grouped by step of the cascade, adjusted for age, sex and acquisition batch; IgA nephropathy (IgAN; 237 biopsies) is shown at left. Immunoglobulin chains were quantified from chain-specific peptides in a second search; IgA2 and IgG4, detected in fewer than five controls, are shown as the percentage of samples with the chain detected. Colors are truncated at ±3, dots mark *q* < 0.05 within each contrast (for immunoglobulins, across the six estimated chains of each diagnosis), and gray cells could not be estimated. Numbers of samples: IgAVN 13, MN 27, LN 20, MPGN 43, CrGN 24, DKD 36, HN 33, MCD 47, TBMN 19, amyloidosis 20 and TMA 9. IgAVN, IgA vasculitis with nephritis; MN, membranous nephropathy; LN, lupus nephritis; MPGN, membranoproliferative glomerulonephritis; CrGN, crescentic glomerulonephritis; DKD, diabetic kidney disease; HN, hypertensive nephrosclerosis; MCD, minimal change disease; TBMN, thin basement membrane nephropathy; TMA, thrombotic microangiopathy.

**Supplementary Figure S2.**
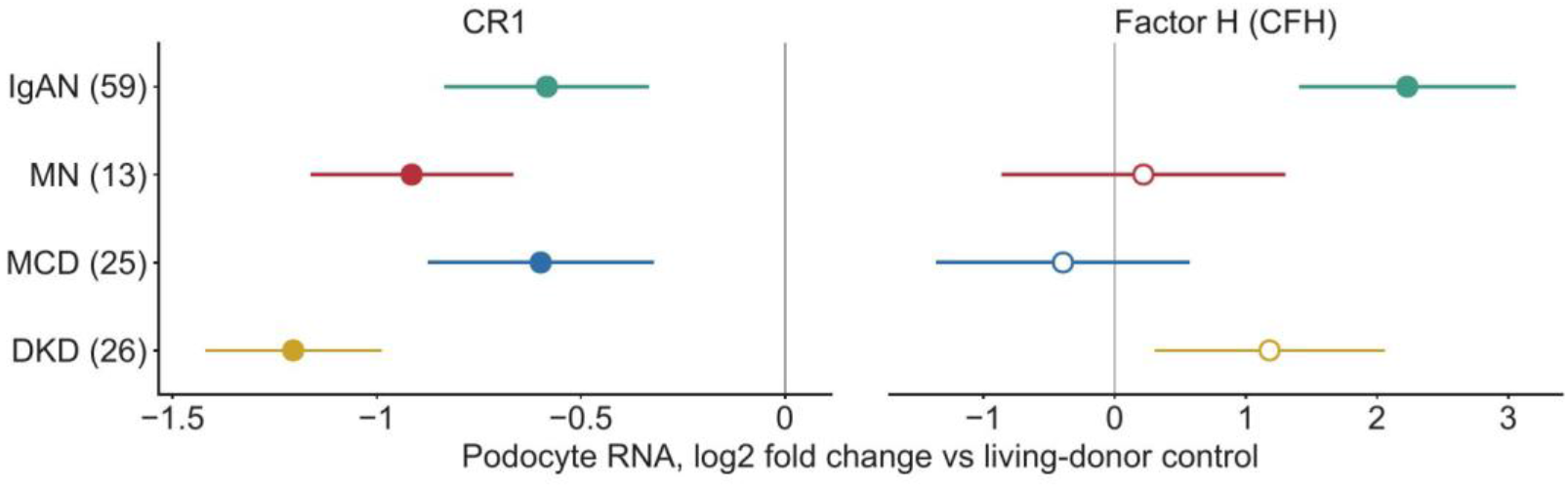
Podocyte CR1 and factor H RNA across glomerular diseases. Podocyte CR1 RNA (left) and factor H (CFH) RNA (right) in IgA nephropathy (59 participants), membranous nephropathy (13), minimal change disease (25) and diabetic kidney disease (26) relative to living-donor controls (24), in participants with at least 20 podocytes: DESeq2 log_2_ fold change with 95% CIs; filled points mark *q* < 0.05. Factor H RNA was estimated in the podocytes without CFHR1 probe transcripts.

**Supplementary Table S1.** Glomerular proteomic samples by diagnosis and acquisition batch, and participants studied by single-cell-level spatial transcriptomics and single-nucleus RNA sequencing.

|  | Glomerular proteomic samples |  |  |  |  |  |  |  |  | Participants |  |
|  | Acquisition batch |  |  |  |  |  |  |  |  |  |  |
| Diagnosis | 1 | 2 | 3 | 4 | 5 | 6 | 7 | 8 | All | Single-cell-level spatial transcriptomics | Single-nucleus RNA sequencing |
|---|---|---|---|---|---|---|---|---|---|---|---|
| IgA nephropathy | 31 | 32 | 38 | 27 | 31 | 29 | 23 | 26 | 237 | 60 | 31 |
| Living-donor control | 6 | 7 | 7 | 7 | 8 | 3 | 7 | 6 | 51 | 24 | 15 |
| *Other diagnoses with at least nine samples* |  |  |  |  |  |  |  |  |  |  |  |
| Minimal change disease | 4 | 7 | 5 | 9 | 2 | 5 | 8 | 7 | 47 | 25 | 15 |
| Membranoproliferative glomerulonephritis | 5 | 5 | 3 | 6 | 3 | 5 | 7 | 9 | 43 | — | — |
| Diabetic kidney disease | 7 | 4 | 6 | 4 | 3 | 2 | 7 | 3 | 36 | 28 | 8 |
| Hypertensive nephropathy | 3 | 6 | 5 | 5 | 1 | 5 | 6 | 2 | 33 | — | — |
| Membranous nephropathy | 7 | 6 | 1 | 3 | 3 | 3 | 2 | 2 | 27 | 13 | 27 |
| Crescentic glomerulonephritis | 3 | 3 | 4 | 4 | 3 | 2 | 2 | 3 | 24 | — | — |
| Lupus nephritis | 1 | 2 | 3 | 2 | 5 | 3 | 2 | 2 | 20 | — | — |
| Amyloidosis | 2 | 1 | 3 | 1 | 1 | 3 | 5 | 4 | 20 | — | — |
| Thin basement membrane nephropathy | 2 | 2 | 1 | 4 | 2 | 1 | 3 | 4 | 19 | — | — |
| IgA vasculitis with nephritis | 1 | 2 | 1 | 2 | 4 | 0 | 1 | 2 | 13 | — | — |
| Thrombotic microangiopathy | 0 | 1 | 1 | 2 | 0 | 1 | 2 | 2 | 9 | — | — |
| *Other diagnoses with fewer than nine samples* |  |  |  |  |  |  |  |  |  |  |  |
| Focal segmental glomerulosclerosis | 0 | 1 | 0 | 2 | 0 | 2 | 0 | 0 | 5 | 4 | 19 |
| Recurrent IgA nephropathy | 1 | 0 | 0 | 0 | 0 | 1 | 1 | 0 | 3 | — | — |
| Light-chain deposition disease | 0 | 0 | 0 | 1 | 1 | 0 | 0 | 0 | 2 | — | — |
| Monoclonal gammopathy-related lesion | 0 | 0 | 0 | 0 | 1 | 0 | 1 | 0 | 2 | — | — |
| C3 glomerulonephritis | 0 | 0 | 0 | 0 | 0 | 2 | 0 | 0 | 2 | — | — |
| C1q nephropathy | 1 | 0 | 1 | 0 | 0 | 0 | 0 | 0 | 2 | — | — |
| Alport syndrome | 0 | 0 | 0 | 0 | 2 | 0 | 0 | 0 | 2 | — | — |
| Cryoglobulinemic glomerulonephritis | 0 | 0 | 0 | 0 | 0 | 0 | 1 | 0 | 1 | — | — |
| Total | 74 | 79 | 79 | 79 | 70 | 67 | 78 | 72 | 598 | 154 | 115 |

One glomerular proteomic sample per biopsy; the living-donor control samples are 51 biopsies, one from each of 51 donors. Every acquisition batch contained samples of IgA nephropathy and living-donor controls. Single-nucleus controls were nephrectomy samples. Of the 125 single-nucleus samples of the KORNERSTONE cohort, 10 did not pass quality control because too few nuclei were recovered (50 to 994 per sample, against at least 1,125 in the 115 analyzed): IgA nephropathy 5, focal segmental glomerulosclerosis 3, minimal change disease 1 and diabetic kidney disease 1. A dash denotes a diagnosis not studied with that method. Among patients with IgA nephropathy, 45 biopsies were analyzed by both proteomics and spatial transcriptomics and three patients contributed to both proteomics and single-nucleus RNA sequencing; no patient with IgA nephropathy was studied by both RNA methods.

**Supplementary Table S2.**
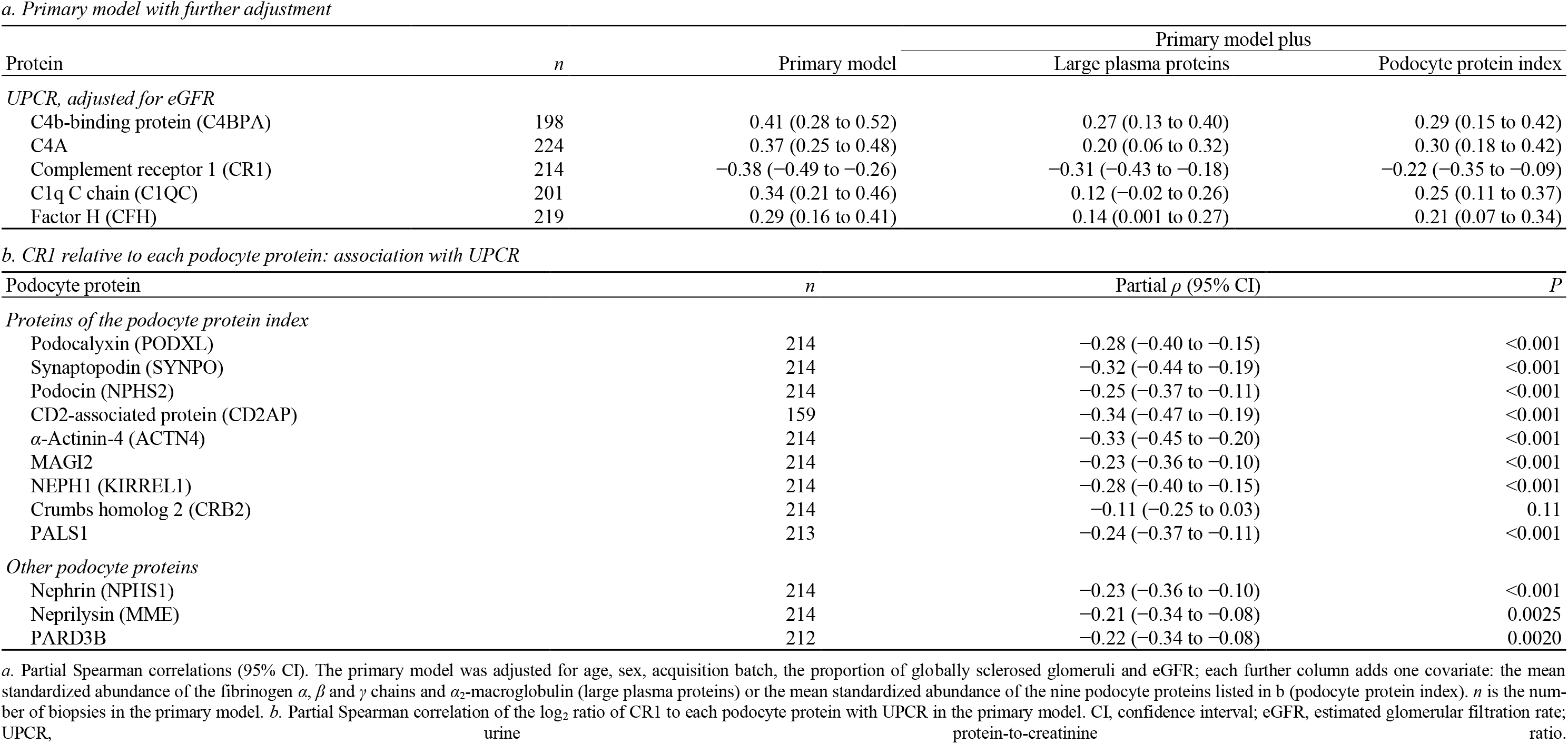
Complement proteins associated with UPCR after further adjustment, and CR1 relative to podocyte proteins in IgA nephropathy.

| *a. Primary model with further adjustment* |  |  |  |  |
|  |  |  | Primary model plus |  |
| Protein | *n* | Primary model | Large plasma proteins | Podocyte protein index |
|---|---|---|---|---|
| *UPCR, adjusted for eGFR* |  |  |  |  |
| C4b-binding protein (C4BPA) | 198 | 0.41 (0.28 to 0.52) | 0.27 (0.13 to 0.40) | 0.29 (0.15 to 0.42) |
| C4A | 224 | 0.37 (0.25 to 0.48) | 0.20 (0.06 to 0.32) | 0.30 (0.18 to 0.42) |
| Complement receptor 1 (CR1) | 214 | −0.38 (−0.49 to −0.26) | −0.31 (−0.43 to −0.18) | −0.22 (−0.35 to −0.09) |
| C1q C chain (C1QC) | 201 | 0.34 (0.21 to 0.46) | 0.12 (−0.02 to 0.26) | 0.25 (0.11 to 0.37) |
| Factor H (CFH) | 219 | 0.29 (0.16 to 0.41) | 0.14 (0.001 to 0.27) | 0.21 (0.07 to 0.34) |
| *b. CR1 relative to each podocyte protein: association with UPCR* |  |  |  |  |
| Podocyte protein | *n* | Partial *ρ* (95% CI) | *P* |  |
| *Proteins of the podocyte protein index* |  |  |  |  |
| Podocalyxin (PODXL) | 214 | −0.28 (−0.40 to −0.15) | <0.001 |  |
| Synaptopodin (SYNPO) | 214 | −0.32 (−0.44 to −0.19) | <0.001 |  |
| Podocin (NPHS2) | 214 | −0.25 (−0.37 to −0.11) | <0.001 |  |
| CD2-associated protein (CD2AP) | 159 | −0.34 (−0.47 to −0.19) | <0.001 |  |
| *α*-Actinin-4 (ACTN4) | 214 | −0.33 (−0.45 to −0.20) | <0.001 |  |
| MAGI2 | 214 | −0.23 (−0.36 to −0.10) | <0.001 |  |
| NEPH1 (KIRREL1) | 214 | −0.28 (−0.40 to −0.15) | <0.001 |  |
| Crumbs homolog 2 (CRB2) | 214 | −0.11 (−0.25 to 0.03) | 0.11 |  |
| PALS1 | 213 | −0.24 (−0.37 to −0.11) | <0.001 |  |
| *Other podocyte proteins* |  |  |  |  |
| Nephrin (NPHS1) | 214 | −0.23 (−0.36 to −0.10) | <0.001 |  |
| Neprilysin (MME) | 214 | −0.21 (−0.34 to −0.08) | 0.0025 |  |
| PARD3B | 212 | −0.22 (−0.34 to −0.08) | 0.0020 |  |

*a.* Partial Spearman correlations (95% CI). The primary model was adjusted for age, sex, acquisition batch, the proportion of globally sclerosed glomeruli and eGFR; each further column adds one covariate: the mean standardized abundance of the fibrinogen *α*, *β* and *γ* chains and *α*<sub>2</sub>-macroglobulin (large plasma proteins) or the mean standardized abundance of the nine podocyte proteins listed in b (podocyte protein index). *n* is the number of biopsies in the primary model. *b.* Partial Spearman correlation of the log<sub>2</sub> ratio of CR1 to each podocyte protein with UPCR in the primary model. CI, confidence interval; eGFR, estimated glomerular filtration rate; UPCR, urine protein-to-creatinine ratio.

**Supplementary Table S3.**
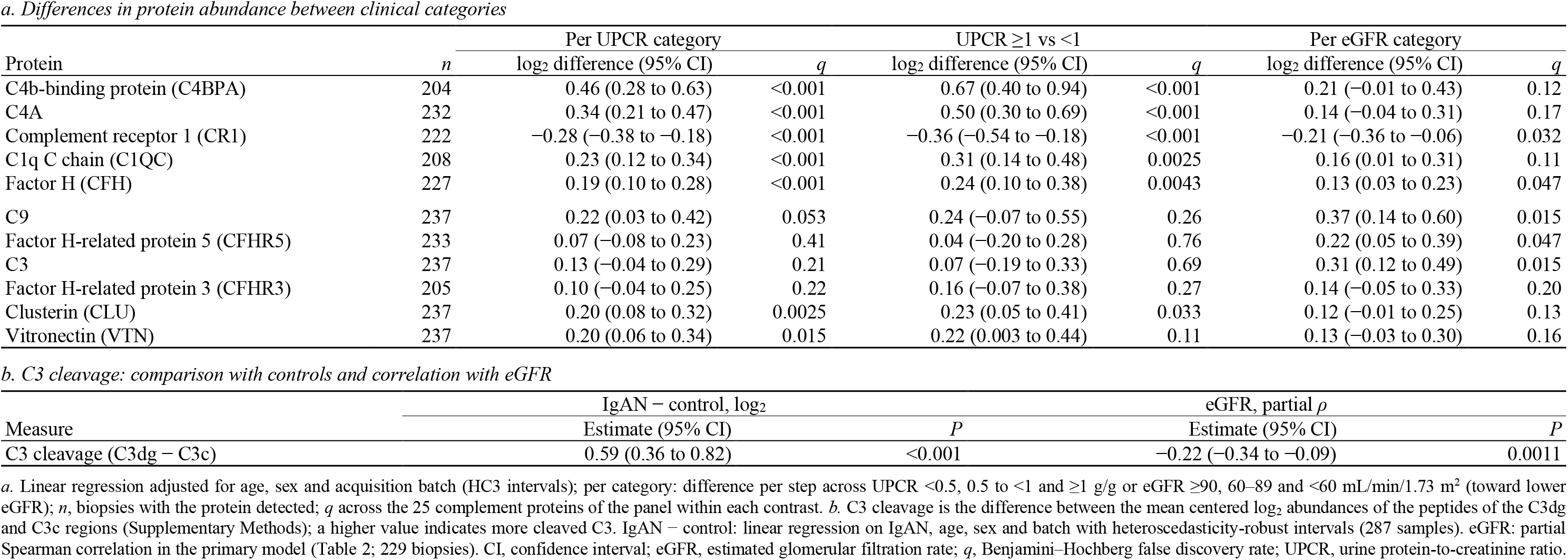
Complement proteins across the clinical categories of UPCR and eGFR in IgA nephropathy, and C3 cleavage.

| *a. Differences in protein abundance between clinical categories* |  |  |  |  |  |  |  |
|  |  | Per UPCR category |  | UPCR ≥1 vs <1 |  | Per eGFR category |  |
| Protein | *n* | log<sub>2</sub> difference (95% CI) | *q* | log<sub>2</sub> difference (95% CI) | *q* | log<sub>2</sub> difference (95% CI) | *q* |
|---|---|---|---|---|---|---|---|
| C4b-binding protein (C4BPA) | 204 | 0.46 (0.28 to 0.63) | <0.001 | 0.67 (0.40 to 0.94) | <0.001 | 0.21 (−0.01 to 0.43) | 0.12 |
| C4A | 232 | 0.34 (0.21 to 0.47) | <0.001 | 0.50 (0.30 to 0.69) | <0.001 | 0.14 (−0.04 to 0.31) | 0.17 |
| Complement receptor 1 (CR1) | 222 | −0.28 (−0.38 to −0.18) | <0.001 | −0.36 (−0.54 to −0.18) | <0.001 | −0.21 (−0.36 to −0.06) | 0.032 |
| C1q C chain (C1QC) | 208 | 0.23 (0.12 to 0.34) | <0.001 | 0.31 (0.14 to 0.48) | 0.0025 | 0.16 (0.01 to 0.31) | 0.11 |
| Factor H (CFH) | 227 | 0.19 (0.10 to 0.28) | <0.001 | 0.24 (0.10 to 0.38) | 0.0043 | 0.13 (0.03 to 0.23) | 0.047 |
| C9 | 237 | 0.22 (0.03 to 0.42) | 0.053 | 0.24 (−0.07 to 0.55) | 0.26 | 0.37 (0.14 to 0.60) | 0.015 |
| Factor H-related protein 5 (CFHR5) | 233 | 0.07 (−0.08 to 0.23) | 0.41 | 0.04 (−0.20 to 0.28) | 0.76 | 0.22 (0.05 to 0.39) | 0.047 |
| C3 | 237 | 0.13 (−0.04 to 0.29) | 0.21 | 0.07 (−0.19 to 0.33) | 0.69 | 0.31 (0.12 to 0.49) | 0.015 |
| Factor H-related protein 3 (CFHR3) | 205 | 0.10 (−0.04 to 0.25) | 0.22 | 0.16 (−0.07 to 0.38) | 0.27 | 0.14 (−0.05 to 0.33) | 0.20 |
| Clusterin (CLU) | 237 | 0.20 (0.08 to 0.32) | 0.0025 | 0.23 (0.05 to 0.41) | 0.033 | 0.12 (−0.01 to 0.25) | 0.13 |
| Vitronectin (VTN) | 237 | 0.20 (0.06 to 0.34) | 0.015 | 0.22 (0.003 to 0.44) | 0.11 | 0.13 (−0.03 to 0.30) | 0.16 |
| *b. C3 cleavage: comparison with controls and correlation with eGFR* |  |  |  |  |  |  |  |
|  | IgAN − control, log<sub>2</sub> |  | eGFR, partial *ρ* |  |  |  |  |
| Measure | Estimate (95% CI) | *P* | Estimate (95% CI) | *P* |  |  |  |
| C3 cleavage (C3dg − C3c) | 0.59 (0.36 to 0.82) | <0.001 | −0.22 (−0.34 to −0.09) | 0.0011 |  |  |  |

*a.* Linear regression adjusted for age, sex and acquisition batch (HC3 intervals); per category: difference per step across UPCR <0.5, 0.5 to <1 and ≥1 g/g or eGFR ≥90, 60–89 and <60 mL/min/1.73 m<sup>2</sup> (toward lower eGFR); *n*, biopsies with the protein detected; *q* across the 25 complement proteins of the panel within each contrast. *b.* C3 cleavage is the difference between the mean centered log<sub>2</sub> abundances of the peptides of the C3dg and C3c regions (Supplementary Methods); a higher value indicates more cleaved C3. IgAN − control: linear regression on IgAN, age, sex and batch with heteroscedasticity-robust intervals (287 samples). eGFR: partial Spearman correlation in the primary model (Table 2; 229 biopsies). CI, confidence interval; eGFR, estimated glomerular filtration rate; *q*, Benjamini–Hochberg false discovery rate; UPCR, urine protein-to-creatinine ratio.

**Supplementary Table S4.** Glomerular complement measures and the course of IgA nephropathy after biopsy.

| *a. Patients, follow-up and events* |  |  |  |  |  |  |  |  |
| Item | Value | Item | Value |  |  |  |  |  |
|---|---|---|---|---|---|---|---|---|
| IgAN biopsies in the proteomic series | 237 | Patients assessable for eGFR outcomes<sup>*a*</sup> | 214 |  |  |  |  |  |
| Median follow-up, years (IQR) | 9.1 (6.4 to 12.7) | Person-years | 1,793 |  |  |  |  |  |
| Sustained 40% eGFR decline or kidney failure (primary), events | 39 | Primary outcome by 5 years (Kaplan–Meier) | 7.7% |  |  |  |  |  |
| Kidney failure, events | 17 | Primary outcome by 10 years (Kaplan–Meier) | 17.6% |  |  |  |  |  |
| Complete MEST-C and blood pressure | 164 |  |  |  |  |  |  |  |
| *b. Hazard ratios for the primary outcome per SD of each glomerular measure* |  |  |  |  |  |  |  |  |
|  | Primary model: age, sex, eGFR and UPCR at biopsy |  |  |  | + MEST-C, MAP, RAS blockade |  |  |  |
| Measure (per SD) | *n*/events | HR (95% CI) | *P* | *q*<sup>*b*</sup> | *n*/events | HR (95% CI) |  |  |
| Terminal complement module score | 213/39 | 1.51 (1.06 to 2.15) | 0.02 | 0.09 | 164/26 | 1.36 (0.87 to 2.14) |  |  |
| C9 | 213/39 | 1.32 (0.95 to 1.84) | 0.09 | – | 164/26 | 1.39 (0.92 to 2.11) |  |  |
| IgA heavy chain (IGHA1) | 212/38 | 1.47 (1.01 to 2.13) | 0.04 | – | 163/25 | 1.47 (0.88 to 2.45) |  |  |
| C3 relative to IgA | 212/38 | 0.87 (0.62 to 1.24) | 0.45 | 0.45 | 163/25 | 0.96 (0.60 to 1.53) |  |  |
| Podocyte module score | 212/39 | 0.73 (0.52 to 1.03) | 0.07 | 0.14 | 163/26 | 0.73 (0.44 to 1.20) |  |  |
| Complement receptor 1 (CR1) | 199/31 | 0.75 (0.50 to 1.13) | 0.17 | 0.23 | 153/20 | 1.19 (0.64 to 2.19) |  |  |
| *c. Chronic eGFR slope and complete remission per SD of each glomerular measure* |  |  |  |  |  |  |  |  |
|  | Chronic eGFR slope, mL/min/1.73 m<sup>2</sup> per year |  |  |  | Complete remission<sup>*c*</sup> |  |  |  |
|  | Primary model |  | + MEST-C, MAP, RAS blockade |  | Primary model |  | + MEST-C, MAP, RAS blockade |  |
| Measure (per SD) | *n* | Difference (95% CI) | *n* | Difference (95% CI) | Remissions/*n* | HR (95% CI) | Remissions/*n* | HR (95% CI) |
| Terminal complement module score | 212 | −0.53 (−0.88 to −0.18) | 163 | −0.37 (−0.78 to 0.04) | 142/211 | 0.85 (0.70 to 1.03) | 110/168 | 0.89 (0.71 to 1.11) |
| C9 | 212 | −0.46 (−0.80 to −0.12) | 163 | −0.39 (−0.78 to 0.00) | 142/211 | 0.91 (0.76 to 1.09) | 110/168 | 0.97 (0.79 to 1.19) |
| IgA heavy chain (IGHA1) | 211 | −0.25 (−0.61 to 0.11) | 162 | −0.04 (−0.49 to 0.40) | 141/210 | 1.01 (0.85 to 1.20) | 109/167 | 1.07 (0.86 to 1.32) |
| C3 relative to IgA | 211 | −0.04 (−0.37 to 0.29) | 162 | −0.11 (−0.50 to 0.27) | 141/210 | 0.95 (0.81 to 1.11) | 109/167 | 0.94 (0.78 to 1.13) |
| Podocyte module score | 211 | 0.48 (0.09 to 0.87) | 162 | 0.41 (−0.03 to 0.85) | 141/210 | 1.06 (0.84 to 1.33) | 109/167 | 1.00 (0.77 to 1.31) |
| Complement receptor 1 (CR1) | 198 | 0.27 (−0.04 to 0.59) | 152 | 0.07 (−0.33 to 0.46) | 133/197 | 1.42 (1.15 to 1.75) | 102/157 | 1.39 (1.06 to 1.83) |

Proteomic measures are residualized on acquisition batch within IgAN and expressed per standard deviation (SD). The primary outcome is a sustained 40% decline in eGFR from biopsy or kidney failure, whichever came first; eGFR thresholds were confirmed over at least 28 days from 3 months after biopsy, and kidney failure was the start of dialysis or kidney transplantation in the hospital records or a sustained eGFR below 15 mL/min/1.73 m<sup>2</sup>. Primary model: age, sex, eGFR and UPCR at biopsy; + MEST-C, MAP, RAS blockade: complete cases. Chronic slope: linear mixed model from 3 months to 10 years. <sup>*a*</sup>Baseline eGFR and at least two eGFR draws from 3 months after biopsy. <sup>*b*</sup>Benjamini–Hochberg across the four measures (terminal complement module score, C3 relative to IgA, podocyte module score, CR1). <sup>*c*</sup>First UPCR below 0.3 g/g, in patients with a baseline UPCR of at least 0.3 g/g; remissions/patients. Follow-up: reverse Kaplan–Meier median with the interquartile range of the last eGFR draw. CI, confidence interval; HR, hazard ratio; MAP, mean arterial pressure; MEST-C, Oxford classification; RAS, renin–angiotensin system; UPCR, urine protein-to-creatinine ratio.

